# Clinical and Mutation Profiling Across Intraductal Papillary Mucinous Neoplasm Grades and Pancreatic Ductal Adenocarcinoma

**DOI:** 10.64898/2026.12.22.26371260

**Authors:** Tiffany L. Siev, Evan W. Davis, Jamie K. Teer, Adam Wojtulewski, Mouktik Isukapalli, Margaret A. Park, Daniel K. Jeong, Kun Jiang, Dung-Tsa Chen, Ghulam Rasool, Jennifer B. Permuth, Aleksandra Karolak

**Affiliations:** Department of Machine Learning, Moffitt Cancer Center and Research Institute, Tampa, FL; Department of Integrative Biology, University of South Florida, Tampa, FL; Department of Cancer Epidemiology, Moffitt Cancer Center and Research Institute, Tampa, FL; Department of Biostatistics and Bioinformatics, Moffitt Cancer Center and Research Institute, Tampa, FL; Department of Support Care Medicine, Moffitt Cancer Center and Research Institute, Tampa, FL; Department of Pathology, Moffitt Cancer Center and Research Institute, Tampa, FL; Department of Gastrointestinal Surgical Oncology and Gastroenterology, Moffitt Cancer Center and Research Institute, Tampa, FL

**Keywords:** Pancreatic cancer, mucinous neoplasms, risk stratification, somatic mutations, intraductal papillary mucinous neoplasms, mutational signatures, machine learning, Kyoto guidelines

## Abstract

**Background:** Distinguishing low-grade and high-grade intraductal papillary mucinous neoplasms (IPMNs) from IPMN-derived and non-IPMN-derived pancreatic ductal adenocarcinoma (PDAC) remains challenging using clinical characteristics alone. We examined clinical classification first and then evaluated whether mutation profiling provides complementary information.

**Methods:** We analyzed 34 tissue samples (12 low-grade IPMN, 7 high-grade IPMN, 7 IPMN-derived PDAC, and 8 non-IPMN-derived PDAC) with available clinical characteristics and targeted genomic profiling. Clinical-only classifiers, clinical classifiers with added binary gene-level mutation flags, and mutation-only and late-fusion classifiers were evaluated using repeated cross-validation and label permutation testing. In a secondary analysis, the same framework was used to predict high-risk stigmata, worrisome features, and main-duct communication. Mutation-based classification used all called variants, somatic and germline, and was repeated after removal of germline variants and of variants below 0.5% or 5% allele frequency. Mutation recurrence, variant allele frequencies, sample overlap, and SBS96 mutational signatures were characterized descriptively, with signatures extracted from germline-filtered variants at or above 5% allele frequency.

**Results:** Clinical-only classifiers achieved moderate and variable discrimination across the four classes (per-class AUC 0.50-0.76); the nine-variable Kyoto model reached a macro one-versus-rest AUC of 0.663 (permutation p = 0.0198). Adding binary mutation flags for *KRAS*, *GNAS*, *TP53*, and *RB1* did not improve the clinical models (macro AUC 0.668 with the Kyoto variables), and the flags alone did not discriminate the groups above chance (macro AUC 0.544). In the 31 patients with SBS96 data, mutation-only AUCs were 0.65, 0.81, 0.50, and 0.70 for low-grade IPMN, high-grade IPMN, IPMN-derived PDAC, and non-IPMN-derived PDAC, respectively. An equal-weight late-fusion model yielded corresponding AUCs of 0.70, 0.80, 0.64, and 0.73 (macro AUC 0.719, versus 0.667 for mutation-only and 0.646 for clinical-only). When germline variants were removed, the mutation-only macro AUC decreased to 0.608 with a 0.5% allele-frequency threshold and to 0.424 with a 5% threshold, and the fusion macro AUC decreased to 0.663 and 0.559, respectively. Neither clinical nor mutational features predicted high-risk stigmata or worrisome features (AUC 0.37-0.67; all p > 0.33), and main-duct communication was predicted only weakly (fusion AUC 0.610, p = 0.18). *KRAS* (24/34), *GNAS* (14/34), and *TP53* (10/34) were the most frequently mutated genes. De novo SBS96 analysis of germline-filtered variants with an allele frequency of at least 5% identified four signatures, one of which matched DNA polymerase epsilon (POLE) proofreading deficiency and was carried by the single *POLE*-mutant, hypermutated IPMN-derived PDAC; the remaining signature assignments require caution since they may reflect technical rather than biological variation.

**Conclusions:** Clinical and genomic features contained partly complementary discriminatory information, particularly for high-grade IPMN, that simple gene-level mutation status did not capture. Because this mutation-based signal decreased as germline and low-allele-frequency variants were removed, it cannot be attributed to somatic tumor biology, and the gains from fusion remain exploratory in this small cohort. The findings support further validation of clinically anchored molecular risk stratification rather than immediate application in clinical decision-making.

**GRAPHICAL ABSTRACT:** 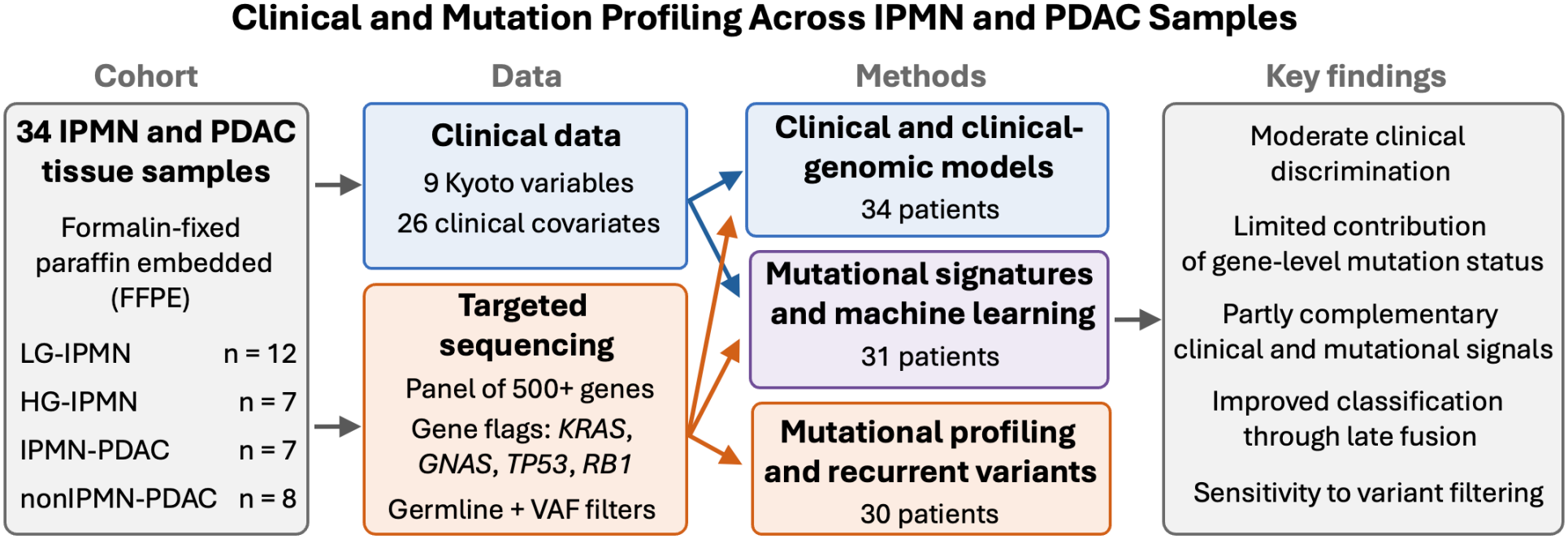

## INTRODUCTION

Pancreatic ductal adenocarcinoma (PDAC) is characterized by exceptionally high mortality rates, presenting a five-year relative survival rate of 13.7%^1^. Furthermore, most patients with PDAC remain asymptomatic until progression to advanced stages, contributing to delayed diagnosis and suboptimal clinical outcomes. PDAC arises from two predominant precursor lesions, microscopic pancreatic intraepithelial neoplasias (PanINs) and macroscopic intraductal papillary mucinous neoplasms (IPMNs)^2^. Progression to invasive carcinoma is uncommon in branch-duct IPMN, reported at approximately 3% five years after diagnosis and 15% at 15 years, but is considerably more frequent in main-duct and mixed-type lesions, at 6-45% and 60-90%, respectively^3^. Accurate risk stratification of IPMNs therefore remains a pressing clinical challenge. Current approaches relying on imaging and histopathologic evaluation lack sufficient precision, resulting in low-risk patients frequently undergoing unnecessary surgical resection, while high-risk lesions may not be identified early enough for effective intervention^4^. This limitation highlights a critical gap in distinguishing indolent from high-risk IPMNs using existing criteria.

To address this challenge, it is vital to consider the broader context of pancreatic cystic lesions. The pancreas gives rise to multiple precursor and neoplastic lesions with distinct malignant potential, including the microscopic, non-cystic PanINs and the mucinous cystic neoplasms and serous cystadenomas^5^. Among these, IPMNs are clinically significant premalignant lesions and established precursors to PDAC. Unlike other neoplasms like microscopic PanIN lesions, IPMNs are visually detectable, enabling clinical surveillance and a higher probability for timely intervention. Yet, this detectability does not necessarily translate into accurate prediction of malignancy^4,6^.

This disconnect between detectability and predictive accuracy has driven increasing interest in molecular characterization as an effective strategy for risk stratification. IPMNs differ from non-IPMN forms at the molecular level^7^, exhibiting genetic mutations that activate distinct signaling pathways, particularly variants in *GNAS^8^* and *PIK3CA^9^*. These molecular alterations, along with additional genomic changes acquired over time, highlight the variable progression of IPMNs, which may remain indolent or advance to higher grades of dysplasia and, in some cases, invasive PDAC.

In response to these limitations, recent studies have been applying molecular profiling to improve the prediction of IPMN stratification and progression^10-20^. Omori et al.^21^ investigated tissues containing both IPMNs and PDAC and identified three distinct biological routes of progression: sequential, branch-off, and de novo. Each route is defined by patterns of mutations in genes such as *KRAS*, *GNAS*, and *TP53*, which are also associated with differences in patient outcomes. Extending this understanding of IPMN molecular heterogeneity, Paniccia et al.^22^ analyzed pancreatic cyst fluid from 1,933 samples using the PancreaSeq sequencing panel and highlighted that specific genetic mutations can accurately identify mucinous cysts and detect advanced neoplasia, representing an improvement over current clinical guidelines. Collectively, these studies underscore that IPMN progression is biologically diverse and highlight the value of genomic profiling^23-25^. Our group has further shown, in resected IPMNs from 101 patients, that reduced tumor *MUC6* expression marks high-grade dysplasia or invasive carcinoma and that a computed tomography (CT)-derived radiomic signature of *MUC6* expression improves guideline-based risk stratification, including for branch-duct lesions^26,27^.

Building on these findings, computational approaches that use high-dimensional genomic data may enhance molecular characterization and improve stratification. By analyzing mutational profiles across IPMNs and PDAC samples, it is possible to explain relationships between lesions and identify patterns associated with progression. This study seeks to evaluate whether: (i) high-grade IPMNs (HG-IPMNs) are molecularly closer to PDAC than low-grade IPMNs (LG-IPMNs), (ii) PDAC developing from IPMNs (IPMN-PDAC) differs from non-IPMN-associated PDAC (nonIPMN-PDAC), (iii) shared or overlapping genomic features exist between IPMNs and nonIPMN-PDAC, and (iv) mutation features add discriminatory information to guideline-based clinical variables. These questions aim to clarify the continuum of progression and improve differentiation between biologically distinct lesion types.

Mutational signatures offer a promising approach to studying the biological factors that drive cancer development. A widely utilized method for extracting mutational signatures is non-negative matrix factorization (NMF)^28,29^, which focuses on the trinucleotide context in which the central base of a three-nucleotide sequence is mutated to another. NMF is valued for its biological interpretability and its robust benchmarking framework based on the Catalogue of Somatic Mutations in Cancer (COSMIC) reference signature database^30^. While widely utilized, these models have limitations, particularly in small datasets and in capturing the full spectrum of mutational processes. While NMF provides an interpretable framework for identifying underlying mutational processes, machine learning (ML) approaches can integrate these signatures with clinical and molecular features to identify complex patterns and improve disease classification and prediction. In this study, clinical and demographic, gene- and variant-level mutation data, alongside mutational landscapes and signatures derived using NMF, are studied with statistical and ML approaches, molecularly characterizing IPMNs and assessing their association with progression and prediction of origin. Our analysis starts with the clinical phenotype and guideline-based assessment, proceeds to the molecular alterations observed across the four tissue groups, and finally tests whether adding mutation-derived features improves classification relative to clinical information alone.

## METHODS

### Cohort and clinical variables

In this study, we analyzed 34 formalin-fixed, paraffin-embedded (FFPE) tissue samples obtained from patients at Moffitt Cancer Center comprising four distinct histopathological categories: LG-IPMN (n = 12 samples), HG-IPMN (n = 7), IPMN-PDAC (n = 7), and nonIPMN-PDAC (n = 8). Hematoxylin and eosin (H&E)-stained slides and the corresponding medical records were reviewed by a pathologist, following the approach described previously^31^. IPMNs were classified according to the highest grade of dysplasia documented in the surgical pathology report. A PDAC was considered IPMN-derived when the invasive carcinoma was associated with, or histologically contiguous with, an IPMN, and was classified as nonIPMN-PDAC when the invasive focus was separate from the IPMN or no IPMN was identified, consistent with a possible de novo origin through the PanIN pathway. Neuroendocrine tumors and metastatic lesions were excluded. All FFPE samples were sequenced using the Moffitt STAR 2.0 Cancer Mutation and Molecular Biomarker Profiling Panel, which examines more than 500 cancer-related genes to generate high-resolution somatic variant information from tumor tissue samples. Raw Variant Call Format (VCF) files, which contain both somatic and germline variant calls, were used as the primary data source for this study. VCF files were generated using an hg19 (GRCh37)-based reference genome. The primary variant-level information contained detailed annotations for each detected mutation, including gene symbol, protein-level variant, and corresponding DNA sequence alteration. Additional attributes associated with each variant, such as variant allele frequency (VAF), sequencing read depth, chromosomal location, and genomic position, were also recorded. Supplementary mutation data were obtained, which included additional exploratory variants annotated with the same feature structure (gene, variant, DNA change, frequency, reads, chromosome, and position), thereby expanding the mutational landscape considered in this study. Sample-level genomic instability metrics were obtained from individual tumor mutational burden (TMB) sheets, which provided categorical TMB classifications (low or high), continuous TMB count values, microsatellite instability (MSI) status, and corresponding MSI quantitative scores. Redundant entries were removed to ensure that each mutation was counted once per sample. Recurrent mutations were then identified through grouped aggregation, with recurrence defined as the presence of a mutation in more than one independent sample. For each recurrent mutation, both the number of affected samples and the distribution of associated tumor classifications were computed. Of the 34 sequenced samples, 31 yielded single base substitution (SBS) matrices suitable for mutational signature analysis (LG-IPMN n = 11, HG-IPMN n = 7, IPMN-PDAC n = 7, and nonIPMN-PDAC n = 6), while three samples (one LG-IPMN and two nonIPMN-PDAC) did not and were therefore preserved for gene- and variant-level analyses only. Gene-level, variant-level, and clinical analyses accordingly use all 34 samples as the denominator, whereas signature-based, mutation-based ML, and clinical-genomic fusion analyses draw on the 31 samples for which trinucleotide matrices were available.

Clinical characteristics were summarized across the four histopathological groups using the accompanying cohort table (**Table 1**). Two clinical feature sets were analyzed: a reduced nine-variable Kyoto-guideline representation and the broader set of clinical covariates. Clinical covariates were matched to all 34 sequenced samples by sample identifier. Entries recorded as not available, unknown, not reported, or missing were treated as missing; no variable exceeded the prespecified 40% missingness limit, and variables with a single observed value were excluded. Serum CA19-9 and bilirubin were log-transformed (log[1 + x]) to reduce the right skew of their distributions (serum CA19-9 ranged from 1.3 to 1,530 U/mL). Ordered categories (main duct dilation, enhancing mural nodule size, body mass index (BMI) category, cyst size category, CA19-9 category, and bilirubin category) were each coded as a single ordinal score, binary variables as a single indicator, and race and cyst location as one indicator per level, giving 36 features from 32 variables. Pairwise Spearman correlations were computed on pairwise-complete observations (**Figure 1A**). Six indicators for which fewer than three patients differed from the most common value were removed (the three race indicators, Hispanic ethnicity, lymphadenopathy, and bilirubin category). For every remaining pair of variables correlated at |r| > 0.80, one variable was removed, keeping the continuous over the ordinal or binary form and then, if needed, the variable with fewer missing values and the lower mean correlation with all other features. This removed main duct dilation, BMI category, CA19-9 category, and cyst size category, leaving 26 features (**Figure 1B**).

**Figure 1.**
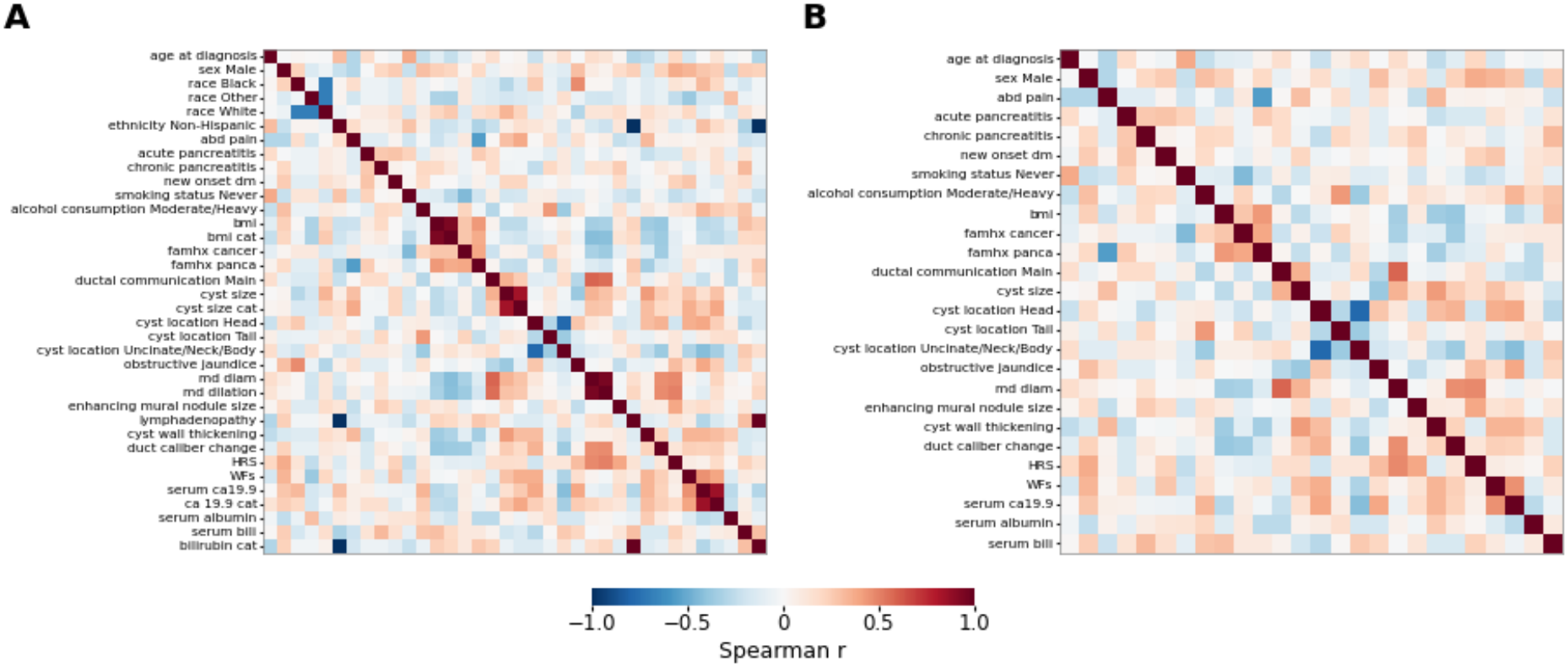
Clinical covariate matrix across the study cohort. (**A**) Pairwise Spearman correlations among the 36 encoded clinical features before pruning. (**B**) Correlations among the 26 features retained after removal of rare indicators and of categorical variables correlated at |r| > 0.80 with their continuous counterparts. Color scale from −1 (blue) to +1 (red). Columns follow the same order as rows.

**TABLE 1.** Cohort characteristics.

| **Characteristic** | **Overall<br>(n = 34)** | **LG-IPMN<br>(n = 12)** | **HG-IPMN<br>(n = 7)** | **IPMN-PDAC<br>(n = 7)** | **nonIPMN-PDAC<br>(n = 8)** |
|---|---|---|---|---|---|
| **DEMOGRAPHICS** |  |  |  |  |  |
| **Age at diagnosis, years, median [IQR]** | 72.2<br>[62.4-77.8] | 70.1<br>[59.9-76.0] | 71.5<br>[61.6-78.0] | 74.1<br>[67.6-81.9] | 72.8<br>[67.8-76.9] |
| **Sex, n (%)** |  |  |  |  |  |
| **Female** | 22 (65%) | 10 (83%) | 4 (57%) | 4 (57%) | 4 (50%) |
| **Male** | 12 (35%) | 2 (17%) | 3 (43%) | 3 (43%) | 4 (50%) |
| **Race, n (%)** |  |  |  |  |  |
| **Black** | 1 (3%) | 0 (0%) | 0 (0%) | 0 (0%) | 1 (12%) |
| **Other** | 1 (3%) | 1 (9%) | 0 (0%) | 0 (0%) | 0 (0%) |
| **White** | 29 (94%) | 10 (91%) | 6 (100%) | 6 (100%) | 7 (88%) |
| **Ethnicity, n (%)** |  |  |  |  |  |
| **Hispanic** | 1 (3%) | 0 (0%) | 1 (17%) | 0 (0%) | 0 (0%) |
| **Non-Hispanic** | 29 (97%) | 10 (100%) | 5 (83%) | 6 (100%) | 8 (100%) |
| **BMI, kg/m<sup>2</sup>, median [IQR]** | 28.6<br>[25.0-33.1] | 28.5<br>[26.0-35.0] | 33.0<br>[30.2-34.6] | 25.0<br>[24.1-28.0] | 27.8<br>[23.9-30.5] |
| **BMI category (WHO), n (%)** |  |  |  |  |  |
| **Normal weight** | 6 (18%) | 1 (8%) | 1 (14%) | 2 (29%) | 2 (25%) |
| **Obese** | 13 (38%) | 5 (42%) | 5 (71%) | 1 (14%) | 2 (25%) |
| **Overweight** | 13 (38%) | 5 (42%) | 1 (14%) | 4 (57%) | 3 (38%) |
| **Underweight** | 2 (6%) | 1 (8%) | 0 (0%) | 0 (0%) | 1 (12%) |
| **Smoking status, n (%)** |  |  |  |  |  |
| **Ever** | 12 (35%) | 2 (17%) | 4 (57%) | 3 (43%) | 3 (38%) |
| **Never** | 22 (65%) | 10 (83%) | 3 (43%) | 4 (57%) | 5 (62%) |
| **Alcohol consumption, n (%)** |  |  |  |  |  |
| **Mild/None** | 30 (88%) | 11 (92%) | 7 (100%) | 5 (71%) | 7 (88%) |
| **Moderate/Heavy** | 4 (12%) | 1 (8%) | 0 (0%) | 2 (29%) | 1 (12%) |
| **Family history of any cancer, n (%)** |  |  |  |  |  |
| **No** | 9 (26%) | 4 (33%) | 0 (0%) | 2 (29%) | 3 (38%) |
| **Yes** | 25 (74%) | 8 (67%) | 7 (100%) | 5 (71%) | 5 (62%) |
| **Family history of pancreatic cancer, n (%)** |  |  |  |  |  |
| **No** | 24 (71%) | 9 (75%) | 4 (57%) | 5 (71%) | 6 (75%) |
| **Yes** | 10 (29%) | 3 (25%) | 3 (43%) | 2 (29%) | 2 (25%) |
| **CLINICAL PRESENTATION** |  |  |  |  |  |
| **Abdominal pain at diagnosis, n (%)** |  |  |  |  |  |
| **No** | 16 (47%) | 5 (42%) | 3 (43%) | 4 (57%) | 4 (50%) |
| **Yes** | 18 (53%) | 7 (58%) | 4 (57%) | 3 (43%) | 4 (50%) |
| **Acute pancreatitis, n (%)** |  |  |  |  |  |
| **No** | 31 (91%) | 12 (100%) | 6 (86%) | 5 (71%) | 8 (100%) |
| **Yes** | 3 (9%) | 0 (0%) | 1 (14%) | 2 (29%) | 0 (0%) |
| **Chronic pancreatitis, n (%)** |  |  |  |  |  |
| **No** | 31 (91%) | 12 (100%) | 6 (86%) | 6 (86%) | 7 (88%) |
| **Yes** | 3 (9%) | 0 (0%) | 1 (14%) | 1 (14%) | 1 (12%) |
| **New-onset diabetes, n (%)** |  |  |  |  |  |
| **No** | 25 (74%) | 9 (75%) | 5 (71%) | 3 (43%) | 8 (100%) |
| **Yes** | 9 (26%) | 3 (25%) | 2 (29%) | 4 (57%) | 0 (0%) |
| **Obstructive jaundice, n (%)** |  |  |  |  |  |
| **Absent** | 30 (88%) | 11 (92%) | 7 (100%) | 7 (100%) | 5 (62%) |
| **Present** | 4 (12%) | 1 (8%) | 0 (0%) | 0 (0%) | 3 (38%) |
| **IMAGING (CT)** |  |  |  |  |  |
| **Ductal communication, n (%)** |  |  |  |  |  |
| **Branch** | 21 (62%) | 9 (75%) | 3 (43%) | 5 (71%) | 4 (50%) |
| **Main** | 13 (38%) | 3 (25%) | 4 (57%) | 2 (29%) | 4 (50%) |
| **Cyst location, n (%)** |  |  |  |  |  |
| **Head** | 13 (38%) | 4 (33%) | 1 (14%) | 2 (29%) | 6 (75%) |
| **Tail** | 4 (12%) | 2 (17%) | 0 (0%) | 2 (29%) | 0 (0%) |
| **Uncinate/Neck/Body** | 17 (50%) | 6 (50%) | 6 (86%) | 3 (43%) | 2 (25%) |
| **Cyst size, cm, median [IQR]** | 2.3 [1.7-3.4] | 2.0 [1.6-2.5] | 2.7 [1.9-3.1] | 2.3 [2.1-4.1] | 3.2 [1.5-3.8] |
| **Cyst size category (Kyoto), n (%)** |  |  |  |  |  |
| **<3 cm** | 21 (62%) | 10 (83%) | 4 (57%) | 4 (57%) | 3 (38%) |
| **≥3 cm** | 13 (38%) | 2 (17%) | 3 (43%) | 3 (43%) | 5 (62%) |
| **Main pancreatic duct diameter, mm, median [IQR]** | 5.5 [4.0-11.8] | 4.0 [2.8-5.5] | 5.0 [2.5-12.0] | 7.0 [5.0-10.0] | 9.5 [5.8-13.2] |
| **Main duct dilation (Kyoto), n (%)** |  |  |  |  |  |
| **5-9 mm** | 10 (29%) | 2 (17%) | 1 (14%) | 3 (43%) | 4 (50%) |
| **None** | 13 (38%) | 8 (67%) | 3 (43%) | 2 (29%) | 0 (0%) |
| **≥10 mm** | 11 (32%) | 2 (17%) | 3 (43%) | 2 (29%) | 4 (50%) |
| **Enhancing mural nodule, n (%)** |  |  |  |  |  |
| **<5 mm** | 2 (6%) | 2 (17%) | 0 (0%) | 0 (0%) | 0 (0%) |
| **None** | 23 (68%) | 9 (75%) | 6 (86%) | 3 (43%) | 5 (62%) |
| **≥5 mm** | 9 (26%) | 1 (8%) | 1 (14%) | 4 (57%) | 3 (38%) |
| **Cyst wall thickening/enhancement, n (%)** |  |  |  |  |  |
| **Absent** | 22 (65%) | 8 (67%) | 5 (71%) | 5 (71%) | 4 (50%) |
| **Present** | 12 (35%) | 4 (33%) | 2 (29%) | 2 (29%) | 4 (50%) |
| **Duct caliber change with distal atrophy, n (%)** |  |  |  |  |  |
| **Absent** | 27 (79%) | 11 (92%) | 7 (100%) | 4 (57%) | 5 (62%) |
| **Present** | 7 (21%) | 1 (8%) | 0 (0%) | 3 (43%) | 3 (38%) |
| **Lymphadenopathy, n (%)** |  |  |  |  |  |
| **Absent** | 33 (97%) | 12 (100%) | 6 (86%) | 7 (100%) | 8 (100%) |
| **Present** | 1 (3%) | 0 (0%) | 1 (14%) | 0 (0%) | 0 (0%) |
| **≥1 high-risk stigma, n (%)** |  |  |  |  |  |
| **Absent** | 14 (41%) | 8 (67%) | 3 (43%) | 2 (29%) | 1 (12%) |
| **Present** | 20 (59%) | 4 (33%) | 4 (57%) | 5 (71%) | 7 (88%) |
| **≥1 worrisome feature, n (%)** |  |  |  |  |  |
| **Absent** | 6 (18%) | 4 (33%) | 1 (14%) | 0 (0%) | 1 (12%) |
| **Present** | 28 (82%) | 8 (67%) | 6 (86%) | 7 (100%) | 7 (88%) |
| **LABORATORY** |  |  |  |  |  |
| **Serum CA19-9, U/mL, median [IQR]** | 24.2 [11.2-138.1] | 14.8 [10.2-17.6] | 14.4 [9.5-37.2] | 165.2 [48.0-479.5] | 603.7 [81.9-1202.5] |
| **CA19-9 category, n (%)** |  |  |  |  |  |
| **High (≥37 U/mL)** | 13 (43%) | 0 (0%) | 2 (33%) | 4 (67%) | 7 (88%) |
| **Normal (<37 U/mL)** | 17 (57%) | 10 (100%) | 4 (67%) | 2 (33%) | 1 (12%) |
| **Serum albumin, g/dL, median [IQR]** | 4.4 [4.1-4.6] | 4.3 [4.0-4.5] | 4.4 [4.3-4.5] | 4.6 [4.1-4.7] | 4.3 [4.1-4.5] |
| **Albumin category, n (%)** |  |  |  |  |  |
| **Normal (3.5-5.0 g/dL)** | 33 (100%) | 11 (100%) | 7 (100%) | 7 (100%) | 8 (100%) |
| **Serum bilirubin, mg/dL, median [IQR]** | 0.5 [0.4-0.7] | 0.5 [0.3-0.6] | 0.7 [0.6-0.9] | 0.5 [0.5-0.6] | 0.6 [0.4-0.8] |
| **Bilirubin category, n (%)** |  |  |  |  |  |
| **High (≥1.3 mg/dL)** | 1 (3%) | 0 (0%) | 1 (14%) | 0 (0%) | 0 (0%) |
| **Normal (<1.3 mg/dL)** | 32 (97%) | 11 (100%) | 6 (86%) | 7 (100%) | 8 (100%) |

Because this correlation screening used no class labels, it was performed once on the full cohort. All label-dependent steps were fitted within the training folds only: missing values were imputed with the training-fold median, and features were standardized within the training fold for the linear and principal component analysis (PCA)-based models. The nine-variable Kyoto model entered the nine Kyoto high-risk stigmata (HRS) and worrisome features (WF) available in the dataset individually: obstructive jaundice, enhancing mural nodule (none, <5 mm, ≥5 mm), main pancreatic duct diameter, cyst size, log-transformed serum CA19-9, acute pancreatitis, new-onset diabetes, cyst wall thickening, and abrupt change in duct caliber with distal atrophy. It did not include the composite HRS and WF flags; lymphadenopathy was excluded because only one patient had it, and cyst growth rate was not recorded. CA19-9 was missing for four patients. For every model, the predicted class was the class with the highest out-of-fold probability, so no class-specific decision threshold was tuned.

### Clinical-only and clinical-genomic classification

Clinical classifiers included regularized multinomial logistic regression with or without PCA, logistic regression with PCA tuned by nested cross-validation, random forest, extremely randomized trees (a random forest variant in which split thresholds are drawn at random rather than optimized), gradient boosting, linear support vector machine (SVM), elastic-net logistic regression, and a soft-voting ensemble (**Table 2**). Clinical-only models were evaluated in all 34 patients by stratified four-fold cross-validation repeated over 50 random seeds and compared by macro one-versus-rest area under the curve (AUC); significance was assessed by label permutation (100 shuffles for the nine-variable Kyoto model; 200 shuffles in three repeats for the 26-feature model). For the clinical-genomic comparison, the nine-variable Kyoto model (logistic regression with PCA, tuned within each training fold) and the mutation model (described under Machine Learning-Based Classification) were evaluated on the same 31 patients and the same folds (stratified five-fold cross-validation, 20 repetitions), and their out-of-fold class probabilities were averaged with equal weights fixed in advance (late fusion). Each model, including the mutation model’s full hyperparameter search, was refit inside every one of 100 label permutations (**Table 3**). To test whether simple gene-level mutation status adds to clinical information, each gene shown in the oncoprint (**Figure 2A**) was encoded as a binary flag for all 34 samples (1, any recorded mutation in the gene; 0, none). The flags passed through the same label-free screening as the clinical variables, so flags present in fewer than three samples were removed, leaving *KRAS*, *GNAS*, *TP53*, and *RB1*. Five feature sets were compared on the same 34 patients and the same splits (stratified four-fold cross-validation over 50 random seeds): (1) the nine Kyoto variables alone, (2) the nine Kyoto variables with the gene flags, (3) the 26 clinical covariates alone, (4) the 26 clinical covariates with the gene flags, and (5) the gene flags alone. Each set used the corresponding primary model from **Table 2** (logistic regression with PCA tuned within each training fold for the Kyoto variables and for the gene flags alone; L2 multinomial logistic regression with PCA for the 26 covariates), and significance was assessed by label permutation with 100 shuffles (**Table 4**). In a secondary analysis, the same framework was used to predict three clinical features in place of histopathological class: the presence of at least one Kyoto HRS, the presence of at least one WF, and main- versus branch-duct communication. For each target, the predictors were all remaining clinical covariates after removal of the target and of the variables that define it (for HRS: obstructive jaundice, enhancing mural nodule, main pancreatic duct diameter and dilation category; for WF: cyst size, enhancing mural nodule, main pancreatic duct diameter and dilation category, lymphadenopathy, cyst wall thickening, abrupt change in duct caliber, acute pancreatitis, new-onset diabetes, and serum CA19-9; for ductal communication: the target only), followed by the same label-free pruning. A binary logistic regression with PCA, tuned within each training fold, was evaluated in all 34 patients by stratified four-fold cross-validation over 50 random seeds. In the 31 patients with SBS96 data, the mutation model retrained on each target, the clinical model, and their equal-weight late fusion were compared on the same folds (stratified five-fold cross-validation, 20 repetitions). Significance was assessed by label permutation with 100 shuffles for the clinical-only model and for the fused model (Table 5). Analyses involving mutation features retained the five-fold, 20-repetition scheme of the original mutation model so that the mutation, clinical, and fusion models could be compared on identical folds, whereas the clinical-only analyses in all 34 patients were run separately with four-fold cross-validation over 50 random seeds.

**Figure 2.**
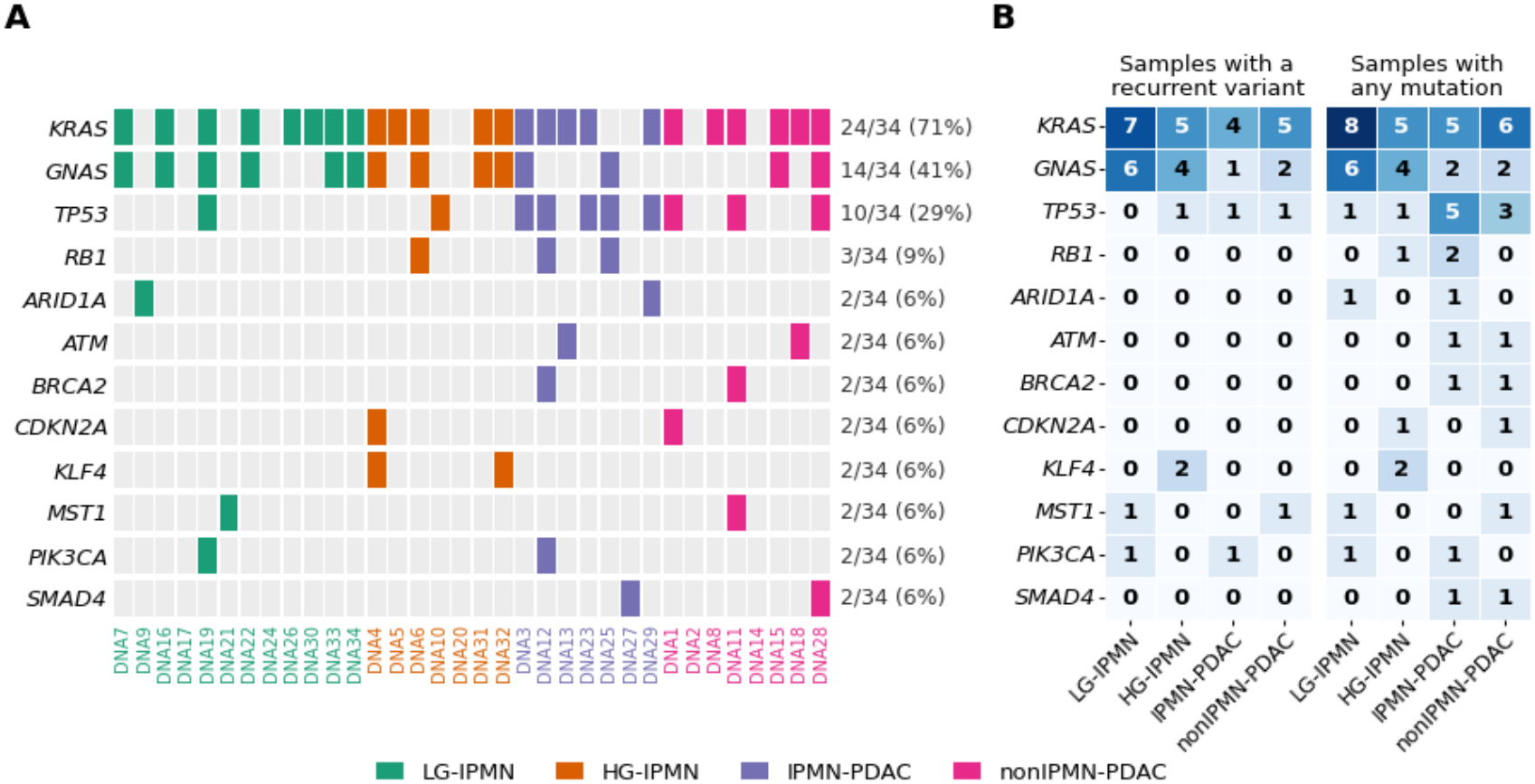
Genomic landscapes. (**A**) Oncoprint illustrating alterations across the four histopathological classifications. (**B**) Sample counts by gene and classification: samples carrying recurrent variants (left) versus samples with any recorded mutation (right).

**TABLE 2.** Clinical-only classification of the four histopathological groups using the nine Kyoto variables or all clinical covariates.

| **Model** | **Macro AUC** | **LG-IPMN AUC** | **HG-IPMN AUC** | **IPMN-PDAC AUC** | **nonIPMN-PDAC AUC** | **Balanced accuracy** | **Accuracy** |
|---|---|---|---|---|---|---|---|
| **Nine Kyoto variables (34 patients)** |  |  |  |  |  |  |  |
| **LR + PCA, tuned (primary)** | **0.663 ± 0.031** | **0.714 ± 0.045** | **0.498 ± 0.054** | **0.679 ± 0.094** | **0.763 ± 0.053** | **0.396 ± 0.063** | **0.418 ± 0.062** |
| L2 LR | 0.661 ± 0.032 | 0.708 ± 0.041 | 0.460 ± 0.043 | 0.700 ± 0.095 | 0.775 ± 0.043 | 0.410 ± 0.064 | 0.426 ± 0.063 |
| L2 LR + PCA | 0.667 ± 0.034 | 0.723 ± 0.043 | 0.481 ± 0.050 | 0.688 ± 0.085 | 0.777 ± 0.047 | 0.408 ± 0.059 | 0.428 ± 0.062 |
| Random forest | 0.641 ± 0.037 | 0.707 ± 0.043 | 0.360 ± 0.075 | 0.659 ± 0.089 | 0.839 ± 0.038 | 0.369 ± 0.060 | 0.405 ± 0.062 |
| **All clinical covariates, 26 features after pruning (34 patients)** |  |  |  |  |  |  |  |
| **L2 LR + PCA (primary)** | **0.614 ± 0.036** | **0.667 ± 0.053** | **0.586 ± 0.071** | **0.536 ± 0.080** | **0.665 ± 0.043** | **0.342 ± 0.054** | **0.363 ± 0.052** |
| Random forest | 0.611 ± 0.027 | 0.734 ± 0.053 | 0.506 ± 0.050 | 0.452 ± 0.070 | 0.751 ± 0.040 | 0.376 ± 0.047 | 0.421 ± 0.047 |
| LR + PCA, tuned | 0.609 ± 0.039 | 0.678 ± 0.050 | 0.604 ± 0.067 | 0.506 ± 0.091 | 0.648 ± 0.059 | 0.359 ± 0.052 | 0.380 ± 0.050 |
| Soft-voting ensemble | 0.599 ± 0.031 | 0.673 ± 0.050 | 0.520 ± 0.058 | 0.503 ± 0.072 | 0.699 ± 0.039 | 0.344 ± 0.050 | 0.372 ± 0.048 |
| Gradient boosting | 0.582 ± 0.033 | 0.676 ± 0.056 | 0.432 ± 0.064 | 0.508 ± 0.091 | 0.711 ± 0.055 | 0.343 ± 0.049 | 0.381 ± 0.049 |
| L2 LR | 0.580 ± 0.032 | 0.667 ± 0.043 | 0.473 ± 0.066 | 0.516 ± 0.077 | 0.663 ± 0.041 | 0.324 ± 0.051 | 0.346 ± 0.053 |
| Extremely randomized trees | 0.555 ± 0.036 | 0.604 ± 0.065 | 0.470 ± 0.062 | 0.467 ± 0.075 | 0.680 ± 0.051 | 0.317 ± 0.052 | 0.342 ± 0.054 |
| Elastic-net LR | 0.555 ± 0.038 | 0.657 ± 0.060 | 0.486 ± 0.072 | 0.427 ± 0.096 | 0.649 ± 0.049 | 0.318 ± 0.043 | 0.339 ± 0.043 |
| Linear SVM | 0.442 ± 0.044 | 0.586 ± 0.083 | 0.291 ± 0.084 | 0.378 ± 0.098 | 0.515 ± 0.087 | 0.257 ± 0.042 | 0.333 ± 0.048 |

Values are mean ± SD across 50 repetitions of stratified four-fold cross-validation in 34 patients; AUCs are one-versus-rest. Primary models are shown in bold. Label-permutation p for macro AUC: nine Kyoto variables, p = 0.0198 (100 shuffles); all clinical covariates, p = 0.0547 (200 shuffles, 3 repeats; macro AUC range across repetitions 0.493-0.682). Chance: AUC 0.50, balanced accuracy 0.25. AUC, area under the receiver operating characteristic curve; LR, logistic regression; PCA, principal component analysis; SD, standard deviation; SVM, support vector machine.

**TABLE 3.** Mutation-only, clinical-only (nine Kyoto variables), and late-fusion classification of the four histopathological groups.

| **Metric** | **Mutation only** | **Clinical only (nine Kyoto variables)** | **Late fusion, equal weights** |
|---|---|---|---|
| Patients (LG / HG / IPMN-PDAC / nonIPMN-PDAC) | 31 (11 / 7 / 7 / 6) | 31 (11 / 7 / 7 / 6) | 31 (11 / 7 / 7 / 6) |
| **Discrimination (one-versus-rest AUC)** |  |  |  |
| Macro AUC | 0.667 ± 0.057 | 0.646 ± 0.038 | 0.719 ± 0.057 |
| Macro AUC, range across repetitions | 0.586-0.764 | 0.592-0.709 | 0.592-0.796 |
| LG-IPMN | 0.654 ± 0.092 | 0.672 ± 0.050 | 0.699 ± 0.098 |
| HG-IPMN | 0.811 ± 0.060 | 0.471 ± 0.068 | 0.799 ± 0.066 |
| IPMN-PDAC | 0.502 ± 0.095 | 0.724 ± 0.062 | 0.645 ± 0.098 |
| nonIPMN-PDAC | 0.699 ± 0.090 | 0.715 ± 0.063 | 0.734 ± 0.057 |
| **Overall classification** |  |  |  |
| Balanced accuracy | 0.387 ± 0.062 | 0.404 ± 0.068 | 0.455 ± 0.072 |
| Accuracy | 0.411 ± 0.064 | 0.410 ± 0.067 | 0.468 ± 0.070 |
| Macro F1 | 0.376 ± 0.065 | 0.395 ± 0.067 | 0.451 ± 0.074 |
| **Sensitivity (recall)** |  |  |  |
| LG-IPMN | 0.541 ± 0.106 | 0.486 ± 0.105 | 0.550 ± 0.097 |
| HG-IPMN | 0.586 ± 0.119 | 0.129 ± 0.089 | 0.550 ± 0.171 |
| IPMN-PDAC | 0.164 ± 0.122 | 0.436 ± 0.160 | 0.279 ± 0.139 |
| nonIPMN-PDAC | 0.258 ± 0.144 | 0.567 ± 0.097 | 0.442 ± 0.121 |
| **Specificity** |  |  |  |
| LG-IPMN | 0.637 ± 0.074 | 0.745 ± 0.050 | 0.675 ± 0.084 |
| HG-IPMN | 0.840 ± 0.065 | 0.777 ± 0.069 | 0.825 ± 0.064 |
| IPMN-PDAC | 0.815 ± 0.080 | 0.821 ± 0.040 | 0.858 ± 0.048 |
| nonIPMN-PDAC | 0.892 ± 0.046 | 0.858 ± 0.051 | 0.904 ± 0.051 |
| **PPV (precision)** |  |  |  |
| LG-IPMN | 0.452 ± 0.084 | 0.510 ± 0.083 | 0.488 ± 0.088 |
| HG-IPMN | 0.534 ± 0.115 | 0.153 ± 0.104 | 0.489 ± 0.139 |
| IPMN-PDAC | 0.220 ± 0.171 | 0.409 ± 0.121 | 0.351 ± 0.165 |
| nonIPMN-PDAC | 0.362 ± 0.171 | 0.502 ± 0.097 | 0.557 ± 0.168 |
| **Significance** |  |  |  |
| Permutation p (macro AUC) | 0.0198 | 0.0396 | 0.0099 |

Values are mean ± SD across 20 repetitions of stratified five-fold cross-validation on the 31 patients with both SBS96 and clinical data; all models were evaluated on the same folds. Mutation features were derived from the unfiltered variant calls; results after germline removal and VAF filtering are given in Table 6. AUCs are one-versus-rest; the predicted class is the class with the highest out-of-fold probability. Chance: AUC 0.50, balanced accuracy 0.25. Permutation p: 100 label shuffles with every model, including the mutation model’s full hyperparameter search, refit inside each shuffle. AUC, area under the receiver operating characteristic curve; HG, high-grade; LG, low-grade; PPV, positive predictive value; SD, standard deviation.

**TABLE 4.** Clinical classification of the four histopathological groups with and without binary gene-level mutation flags.

| **Feature set (features)** | **Macro AUC** | **LG-IPMN AUC** | **HG-IPMN AUC** | **IPMN-PDAC AUC** | **nonIPMN-PDAC AUC** | **Balanced accuracy** | **Permutation p** |
|---|---|---|---|---|---|---|---|
| **Nine Kyoto variables (34 patients)** |  |  |  |  |  |  |  |
| Kyoto variables (9) | 0.663 ± 0.031 | 0.714 ± 0.045 | 0.498 ± 0.054 | 0.679 ± 0.094 | 0.763 ± 0.053 | 0.396 ± 0.063 | 0.0198 |
| Kyoto variables + gene flags (13) | 0.668 ± 0.045 | 0.747 ± 0.060 | 0.457 ± 0.081 | 0.752 ± 0.088 | 0.714 ± 0.073 | 0.410 ± 0.055 | 0.0198 |
| **All clinical covariates (34 patients)** |  |  |  |  |  |  |  |
| All clinical covariates (26) | 0.614 ± 0.036 | 0.667 ± 0.053 | 0.586 ± 0.071 | 0.536 ± 0.080 | 0.665 ± 0.043 | 0.342 ± 0.054 | 0.0547 |
| All clinical covariates + gene flags (30) | 0.653 ± 0.032 | 0.790 ± 0.048 | 0.520 ± 0.068 | 0.648 ± 0.079 | 0.655 ± 0.044 | 0.395 ± 0.043 | 0.0594 |
| **Gene flags alone (34 patients)** |  |  |  |  |  |  |  |
| Gene flags only (4) | 0.544 ± 0.038 | 0.601 ± 0.057 | 0.425 ± 0.068 | 0.672 ± 0.101 | 0.478 ± 0.083 | 0.260 ± 0.050 | 0.2376 |

Values are mean ± SD across 50 repetitions of stratified four-fold cross-validation in 34 patients, with the same folds for every feature set; AUCs are one-versus-rest. Gene flags: 1 if the sample carries any recorded mutation in the gene, 0 otherwise. Of the 12 genes mutated in at least two samples (Figure 2A), only *KRAS*, *GNAS*, *TP53*, and *RB1* were mutated in three or more samples and were retained. Models: logistic regression with PCA tuned within each training fold for the Kyoto variables and for the gene flags alone; L2 multinomial logistic regression with PCA for the all-covariate sets (the primary models of Table 2). Permutation p for macro AUC: 100 label shuffles (all clinical covariates without gene flags: 200 shuffles in 3 repeats, as in Table 2). Chance: AUC 0.50, balanced accuracy 0.25. AUC, area under the receiver operating characteristic curve; PCA, principal component analysis; SD, standard deviation.

**TABLE 5.** Prediction of guideline-defined features and ductal communication from clinical and mutational data.

| **Target (positive / negative)** | **Clinical predictors** | **Clinical only, 34 patients** | **Permutation p** | **Mutation only, 31 patients** | **Clinical only, 31 patients** | **Combined, 31 patients** | **Permutation p (combined)** |
|---|---|---|---|---|---|---|---|
| ≥1 HRS (20 / 14; 18 / 13) | 22 | 0.510 ± 0.082 | 0.5149 | 0.412 ± 0.094 | 0.560 ± 0.081 | 0.481 ± 0.078 | 0.5149 |
| ≥1 WF (28 / 6; 25 / 6) | 17 | 0.638 ± 0.080 | 0.3465 | 0.370 ± 0.103 | 0.670 ± 0.082 | 0.557 ± 0.101 | 0.3366 |
| Main-duct communication (13 / 21; 12 / 19) | 25 | 0.593 ± 0.055 | 0.2673 | 0.566 ± 0.064 | 0.585 ± 0.070 | 0.610 ± 0.058 | 0.1782 |

AUC values are mean ± SD across repetitions. Mutation features were derived from the unfiltered variant calls; results after germline removal and VAF filtering are given in Table 6. Positive / negative counts are given for all 34 patients and, after the semicolon, for the 31 patients with SBS96 data. Clinical predictors: all clinical covariates except the target and the variables that define it, after label-free pruning. Clinical only, 34 patients: binary logistic regression with PCA tuned within each training fold, 50 repetitions of stratified four-fold cross-validation. Mutation only, clinical only, and combined, 31 patients: the mutation model of Table 3 retrained on each target, the clinical model, and their equal-weight average, evaluated on the same folds over 20 repetitions of stratified five-fold cross-validation. Permutation p: 100 label shuffles with every model refit inside each shuffle. Chance: AUC 0.50. HRS, high-risk stigmata; WF, worrisome features; AUC, area under the receiver operating characteristic curve; PCA, principal component analysis; SD, standard deviation.

### Mutation profiling and recurrent variants

All statistical analyses and visualizations were conducted in Python 3 (RRID:SCR_008394)^32^ using the pandas (RRID:SCR_018214), NumPy (RRID:SCR_008633), Seaborn (RRID:SCR_018132), Matplotlib (RRID:SCR_008624), SciPy (RRID:SCR_008058), and openpyxl libraries. Gene-level mutation counts were aggregated and reshaped into gene-by-classification matrices, where each entry is the number of distinct samples of a given histopathological group in which a recurrent variant of that gene was observed. A sample carrying two recurrent variants of the same gene contributes once. A parallel matrix counted samples with any recorded mutation in the gene (**Figure 2B**). Heatmaps of these matrices were generated using the Seaborn library. These matrices were subjected to hierarchical clustering to identify patterns of co-occurrence and tumor subtype concentrations. Clustered heatmaps were generated by average-linkage hierarchical clustering on Euclidean distances (SciPy) and drawn with Matplotlib, with color gradients representing the frequency of mutations across samples. This approach enabled the identification of mutation patterns within specific tumor classes while preserving overall relationships between genes and tumor subtypes. Sankey diagrams were generated using Matplotlib to visualize relationships between gene-variant combinations and tumor classifications, with nodes representing gene-variant pairs and tumor subtypes and weighted edges reflecting the number of samples in which a given mutation was observed within each classification group. This representation visualizes mutation associations and distribution across tumor subtypes, highlighting both shared and subtype-specific alterations.

#### Pairwise mutation similarity analysis

Pairwise mutation overlap between samples was computed using defined mutation identifiers derived from gene, variant, and DNA change annotations. The comparison was restricted to 30 samples in which at least one variant was called, giving 435 possible sample pairs. For each pair of samples, the number of shared mutations was calculated as the intersection of their respective mutation sets. The pairwise mutation overlap matrix was visualized as a lower-triangular heatmap, where each cell represents the number of shared mutation identifiers between a pair of samples. Samples were ordered according to histopathological classification and then by sample identifier in the visualization. Axis labels were color-coded by tumor subtype to distinguish within-group from between-group similarities. Heatmaps were generated using Matplotlib, with missing values masked to emphasize the triangular structure.

Associations between individual genes and histopathological classes were tested with one-versus-rest Fisher exact tests for each of the 12 genes mutated in more than one sample against each of the four classes, with Benjamini-Hochberg correction across the 48 tests. Age at diagnosis and total substitution burden were compared across classes by Kruskal-Wallis tests. To assess the substitution matrices, total substitution burden was compared with panel TMB by Spearman correlation and with the proportion of C>T substitutions at CpG dinucleotides by Pearson correlation, pairwise cosine similarity between sample profiles was compared within versus between classes by a two-sided Mann-Whitney U test, and the variance structure of the 31 profiles was summarized by PCA.

### Mutational signatures and genomic machine learning

Two distinct analytical strategies were employed to distinguish the biological characterization of mutational processes from the assessment of predictive information. For de novo mutational signature extraction, variants annotated as germline and those with a VAF below 5% were excluded to reduce potential non-somatic and technical contributions. In contrast, the primary machine-learning analysis retained all called variants to explore their collective discriminatory potential, irrespective of their biological origin. Additional filtering experiments were performed to assess the sensitivity of classification performance to variant selection.

Mutational signatures were analyzed using the SigProfiler suite, including SigProfilerExtractor (RRID:SCR_023121)^33^. The filtered VCF files were processed with SigProfilerMatrixGenerator (RRID:SCR_023122)^34^ to generate mutational matrices for signature extraction. The filtered files were not restricted to the panel’s target regions and may still contain low-confidence calls that are excluded from the panel’s reported somatic variants. Mutations were categorized into standard classes, including SBS, double base substitutions (DBS), and insertions and deletions (ID). Given their extensive characterization and biological interpretability, subsequent analyses focused on SBS mutations.

Specifically, mutations were organized according to the SBS96 classification scheme, which stratifies six base substitution types (C>A, C>G, C>T, T>A, T>C, T>G) within their trinucleotide sequence context, yielding 96 distinct mutation categories. Mutational signatures were extracted using NMF, which decomposes the mutational count matrix into a set of latent signatures and corresponding sample-specific contributions. Extracted signatures were compared against reference signatures from the COSMIC database (RRID:SCR_002260) using similarity metrics to suggest candidate mutagenic processes.

#### Machine learning-based classification

To assess the predictive capacity of mutational features, supervised classification was implemented in Python using the scikit-learn library (RRID:SCR_002577)^35^. Five model configurations were compared: L2-regularized multinomial logistic regression with and without PCA, linear SVMs, extremely randomized trees, and gradient boosting. A single flat four-class model was used. Input features comprised binary gene-level mutation flags for genes mutated in at least two samples, the TMB and MSI metrics from the panel workbook, the six collapsed substitution classes, and the COSMIC signature exposures, integrating gene-level with process-level genomic information. Substitution matrices for classification were generated in the same way from the unfiltered VCF files, which include germline variants and low-confidence calls in addition to somatic mutations. Both inherited and somatic variants may contribute to tumor biology, and the aim of this analysis was prediction rather than the identification of mutational processes.

The de novo mutational signatures were used exclusively for descriptive molecular characterization and were not included as predictors in the machine-learning models. Instead, reference-signature exposure estimates were obtained independently for each sample by refitting its SBS96 profile to the COSMIC reference catalogue. The trinucleotide profile alone contributes 96 variables while the cohort comprises 31 patients. Exposures were therefore estimated by non-negative least squares refitting against COSMIC v3.6 using the exome-normalized catalogue rather than the genome catalogue. Refitting used the 82 v3.6 signatures remaining after the 19 that COSMIC designates as possible sequencing artifacts were excluded, and the resulting exposures were centered log-ratio transformed so that they were treated as compositional rather than independent quantities. The de novo decomposition reported in the Results was performed against COSMIC v3.5, so the two analyses are reported against different releases and the ML features are taken from the v3.6 refit throughout.

Model and hyperparameter selection was performed by an inner three-fold grid search conducted within every outer training fold. Performance was estimated by repeated stratified five-fold cross-validation with 20 repetitions and evaluated using a one-versus-rest approach, with the AUC computed for each class to assess discrimination performance. Total substitution burden was regressed out of every feature using coefficients estimated on the training rows alone, and scaling and variance filtering were likewise fit inside the training fold only. Significance was assessed by label permutation tests of 100 shuffles, on balanced accuracy and on macro AUC, in which the entire model search was re-run within each permutation. A stratified dummy classifier was evaluated under the same protocol as a baseline. To evaluate the effect of variant filtering, the mutation-only and fusion analyses of the four histopathological groups and of the guideline targets were repeated on the same folds using matrices generated after removal of germline-annotated variants and of variants below a VAF of 0.5% or 5% (**Table 6**).

**TABLE 6.** Sensitivity of mutation-based classification to germline removal and VAF filtering.

| **Metric** | **Unfiltered** | **Germline removed, VAF ≥ 0.5%** | **Germline removed, VAF ≥ 5%** |
|---|---|---|---|
| Substitutions per sample, median | 65,311 | 25,356 | 302 |
| **Four-class classification, mutation only** |  |  |  |
| Macro AUC | 0.667 ± 0.057 | 0.608 ± 0.046 | 0.424 ± 0.038 |
| LG-IPMN AUC | 0.654 ± 0.092 | 0.519 ± 0.082 | 0.403 ± 0.087 |
| HG-IPMN AUC | 0.811 ± 0.060 | 0.668 ± 0.082 | 0.365 ± 0.103 |
| IPMN-PDAC AUC | 0.502 ± 0.095 | 0.586 ± 0.081 | 0.486 ± 0.105 |
| nonIPMN-PDAC AUC | 0.699 ± 0.090 | 0.659 ± 0.081 | 0.441 ± 0.095 |
| Balanced accuracy | 0.387 ± 0.062 | 0.331 ± 0.090 | 0.205 ± 0.055 |
| Permutation p (balanced accuracy) | 0.0594 | 0.0198 | 0.4653 |
| Permutation p (macro AUC) | 0.0198 | 0.0594 | 0.8515 |
| **Four-class classification, late fusion with the nine Kyoto variables** |  |  |  |
| Macro AUC | 0.719 ± 0.057 | 0.663 ± 0.042 | 0.559 ± 0.055 |
| Balanced accuracy | 0.455 ± 0.072 | 0.384 ± 0.068 | 0.303 ± 0.053 |
| Permutation p (macro AUC) | 0.0099 | 0.0297 | 0.2376 |
| **Guideline targets, mutation only (AUC)** |  |  |  |
| ≥1 HRS | 0.412 ± 0.094 | 0.556 ± 0.067 | 0.361 ± 0.075 |
| ≥1 WF | 0.370 ± 0.103 | 0.335 ± 0.066 | 0.403 ± 0.071 |
| Main-duct communication | 0.566 ± 0.064 | 0.538 ± 0.087 | 0.649 ± 0.098 |
| **Guideline targets, late fusion (AUC; permutation p)** |  |  |  |
| ≥1 HRS | 0.481 ± 0.078; 0.5149 | 0.576 ± 0.067; 0.3069 | 0.478 ± 0.082; 0.5446 |
| ≥1 WF | 0.557 ± 0.101; 0.3366 | 0.541 ± 0.090; 0.3663 | 0.564 ± 0.085; 0.3663 |
| Main-duct communication | 0.610 ± 0.058; 0.1782 | 0.574 ± 0.083; 0.2772 | 0.666 ± 0.073; 0.0891 |

Values are mean ± SD across 20 repetitions of stratified five-fold cross-validation on the 31 patients with SBS96 data; every filtering level used the same folds, models, and hyperparameter search. Unfiltered results are those of Tables 3 and 5. The clinical-only model does not depend on variant filtering (four-class macro AUC 0.646, permutation p = 0.0396; guideline targets as in Table 5). Germline removal used the panel’s germline annotation. Permutation p: 100 label shuffles with every model refit inside each shuffle. Chance: AUC 0.50, balanced accuracy 0.25. AUC, area under the receiver operating characteristic curve; HRS, high-risk stigmata; SD, standard deviation; VAF, variant allele frequency; WF, worrisome features.

## RESULTS

### Clinical characteristics and guideline-based risk assessment

Median age at diagnosis was 72.2 years (interquartile range [IQR] 62.4-77.8); 22 of 34 participants (65%) were female. Age did not differ detectably across groups (descriptive Kruskal-Wallis p = 0.601). Cohort-level clinical characteristics and missingness are summarized in the cohort table (**Table 1**).

Most pairs among the 36 encoded clinical features were weakly correlated (**Figure 1A**). The strongest positive correlations were between each guideline-categorized variable and the continuous measurement from which it was derived: main duct dilation category with main pancreatic duct diameter (r = 0.946), BMI category with BMI (r = 0.940), CA19-9 category with serum CA19-9 (r = 0.859), and cyst size category with cyst size (r = 0.843). Negative correlations appeared between mutually exclusive levels of the same variable, such as the race indicators and the cyst-location indicators. Near-perfect correlations also appeared among indicators recorded in only one patient each (Hispanic ethnicity, lymphadenopathy, and elevated bilirubin), reflecting the coincidence of rare values rather than informative associations.

After these rare indicators and the four redundant categorical forms were removed, 26 features remained and no two retained variables were correlated above |r| = 0.80 (**Figure 1B**).

### Expanded clinical variables provide moderate but unstable discrimination

A model based on nine Kyoto variables achieved an observed macro one-versus-rest AUC of 0.663 (label-permutation p = 0.0198; **Table 2**). Its row-normalized confusion matrix indicated that LG-IPMN and nonIPMN-PDAC were identified more frequently than HG-IPMN and IPMN-PDAC (correct classification rates of 0.51 for LG-IPMN, 0.55 for nonIPMN-PDAC, 0.15 for HG-IPMN, and 0.37 for IPMN-PDAC). Thus, clinical guideline features alone showed heterogeneous performance across the diagnostic categories. With all 26 clinical covariates, several models clustered across random seeds around a macro AUC of 0.60-0.62, including L2 multinomial logistic regression with PCA and random forest (**Table 2**). The L2-regularized multinomial logistic regression model with PCA correctly classified 47% of LG-IPMN, 25% of HG-IPMN, 24% of IPMN-PDAC, and 41% of nonIPMN-PDAC cases, indicating limited discrimination across the four diagnostic groups. Its observed macro AUC was 0.614 (label-permutation p = 0.0547; **Table 2**). Adding the remaining clinical covariates did not improve on the guideline variables: the 26-feature model’s macro AUC (0.614) was lower than that of the nine-variable Kyoto model (0.663), with lower AUCs for LG-IPMN, IPMN-PDAC, and nonIPMN-PDAC and a higher AUC only for HG-IPMN (0.59 versus 0.50; **Table 2**). In a permutation-importance analysis of this model, serum CA19-9, obstructive jaundice, acute pancreatitis, new-onset diabetes, and cyst location had the largest positive contributions to balanced accuracy. These are model-specific importance estimates, not causal effects or evidence of independent association.

### Genomic landscape reveals shared drivers and group-specific tendencies

The distribution of gene mutations across tissue samples and histopathological classifications was visualized using an oncoprint (**Figure 2A**). The most frequently mutated genes were *KRAS*, *GNAS*, and *TP53*. Across the full cohort, *KRAS* was mutated in 24 of 34 samples (71%), *GNAS* in 14 (41%), and *TP53* in 10 (29%). *RB1* mutations were identified in three samples (9%), while *ARID1A*, *ATM*, *BRCA2*, *CDKN2A*, *KLF4*, *MST1*, *PIK3CA*, and *SMAD4* were each mutated in two samples (6%). *KRAS* mutations were observed across all diagnostic groups, whereas *GNAS* mutations were more frequent in IPMN samples. Comparison of recurrent variants and overall gene mutation frequencies further revealed differences across classifications (**Figure 2B**). Recurrent *KRAS* variants were present in 7, 5, 4, and 5 samples across LG-IPMN, HG-IPMN, IPMN-PDAC, and nonIPMN-PDAC, respectively, compared with any *KRAS* mutation in 8, 5, 5, and 6 samples. *GNAS* recurrent-variant counts were 6, 4, 1, and 2, while any *GNAS* mutation was observed in 6, 4, 2, and 2 samples. Recurrence denotes a specific shared variant rather than simply any alteration in the gene.

A difference in nomenclature also bears on the comparison with published studies. The *GNAS* variants identified in this cohort are annotated as R844H, R844C, and R844S, whereas the IPMN-associated hotspot is conventionally reported at codon 201, as R201H and R201C^8^, the annotation used throughout the IPMN literature including Omori et al. and Paniccia et al. The 643-residue offset corresponds to the difference between the extra-large and the canonical Gs-alpha transcripts, indicating that the R844 variants reported here are the same hotspot alterations described in those studies rather than distinct events, and all comparisons with published studies in this report are made on that basis.

Additional differences were observed for *KLF4*, *PIK3CA*, and *MST1*. *KLF4* mutations were identified in HG-IPMN but not in LG-IPMN, whereas *PIK3CA* and *MST1* mutations were observed in individual LG-IPMN samples but not in HG-IPMN. Among invasive tumors, *PIK3CA* mutations were observed in IPMN-PDAC, while *MST1* mutations were identified in nonIPMN-PDAC. Although *TP53* mutations were detected across several diagnostic groups, recurrent *TP53* variants were not identified in LG-IPMN. Together, these findings suggest differences in mutation profiles across IPMN grades and invasive pancreatic cancer classifications, although the small sample size limits conclusions regarding their association with disease progression. Tested formally, none of these distributions survives correction for multiple comparisons, likely attributable to the limited sample size, given the exploratory nature of these analyses. One-versus-rest Fisher exact tests across the 12 genes mutated in more than one sample and the four classifications returned two nominally significant results, *TP53* in IPMN-PDAC (5 of 7 samples versus 5 of the remaining 27, p = 0.014) and *KLF4* in HG-IPMN (2 of 7 versus 0 of 27, p = 0.037), and neither survived Benjamini-Hochberg correction across the 48 tests (q = 0.67 and 0.90, respectively).

### Recurrent variants, allele fractions, and inter-sample overlap

The dendrograms connect genes and classifications with similar mutation patterns, where shorter branch heights indicate greater similarity (**Figure 3A**). Among the genes, *MST1* and *PIK3CA* cluster most closely together, indicating highly similar mutation frequencies across the classifications. *KLF4* and *TP53* form a second closely related cluster, and these two gene clusters are then grouped together before joining the more distinct *KRAS-GNAS* cluster at a higher linkage distance. In the classification dendrogram, the two carcinoma groups cluster together, HG-IPMN follows, and LG-IPMN is the most distinct of the four. This ordering is consistent with progression from LG-IPMN toward invasive disease, but it is computed from counts for six genes across four groups and reverses if a single sample’s *KRAS* assignment changes, so it is best read for descriptive purposes. The flow of specific gene variants into tissue classifications was demonstrated via a Sankey diagram (**Figure 3B**). Unlike the previous heatmap, the Sankey diagram analyzes which specific variants occur in which classifications, the strength of association between variant and tissue type, and whether variants represent a commonality or are classification-specific.

**Figure 3.**
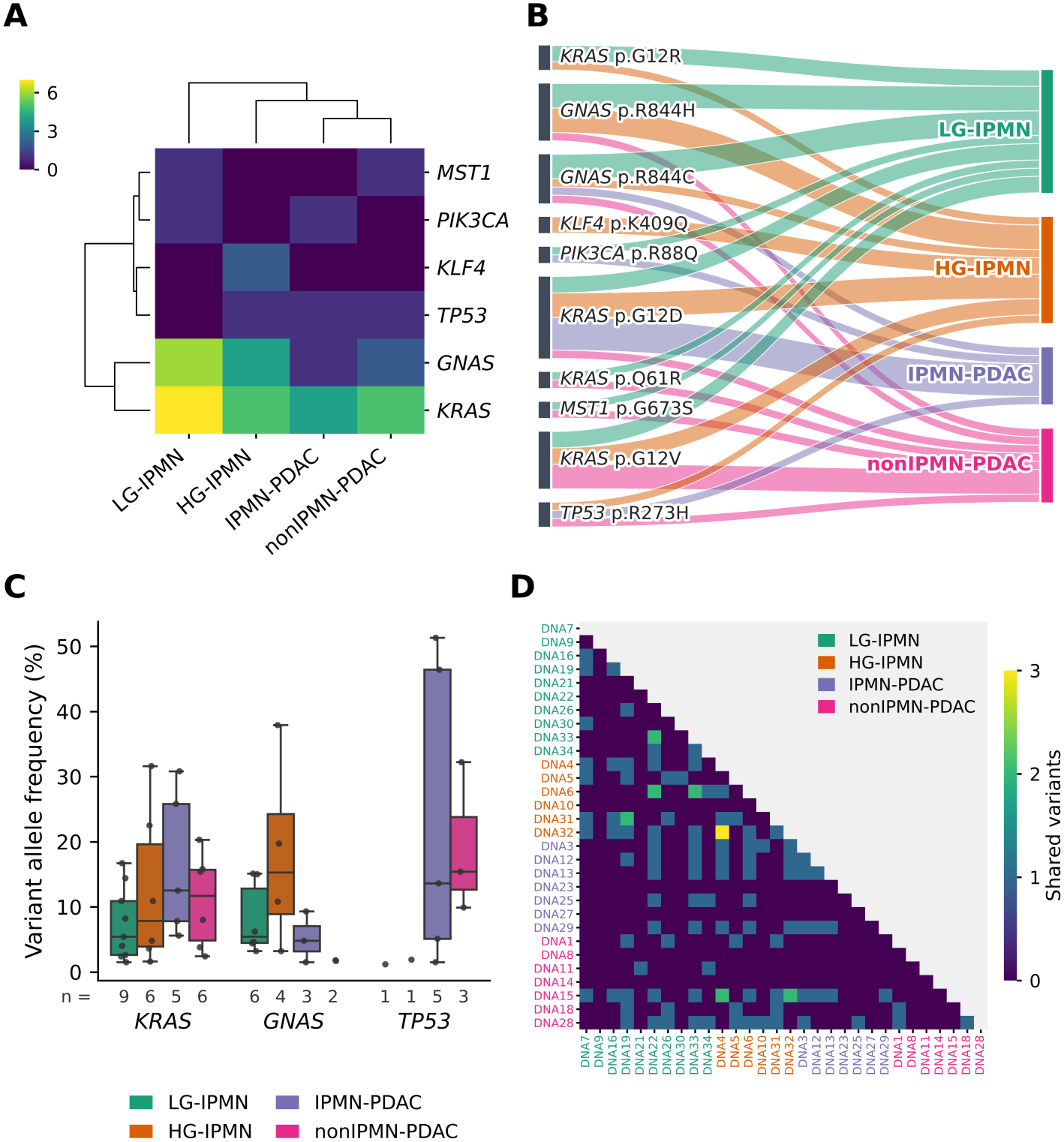
Recurrent variants, allele fractions, and inter-sample overlap. (**A**) Clustered heatmap of the number of samples per classification carrying a recurrent variant in each gene. (**B**) Variant-to-classification connections for the 10 recurrent variants; flow width reflects the number of samples and flows are colored by histopathological classification. (C) VAFs for *KRAS*, *GNAS*, and *TP53* by histopathological classification. Individual observations are shown; boxplots appear only for groups with at least three observations. (**D**) Pairwise overlap of mutation identifiers across the 30 samples with at least one called variant. Similarity represents shared observed variants rather than phylogenetic relatedness.

Specific mutation variants measured include *KLF4* K409Q; *KRAS* G12D, G12R, G12V, Q61R; *GNAS* R844H, R844C; *TP53* R273H; *PIK3CA* R88Q; and *MST1* G673S. Variants observed in a single sample only are not shown, since the diagram is restricted to variants recurrent in two or more samples.

Recurrence is defined at the level of the exact DNA change, so *KRAS* Q61H, which occurs in two samples through two different nucleotide substitutions (c.183A>T and c.183A>C), falls outside the diagram; *KRAS* Q61L, *KRAS* G13D, *GNAS* R844S, and *GNAS* N922H are likewise excluded. The weight of each flow corresponds to the number of occurrences of that exact variant within a specific classification. *KRAS* variants account for 21 of the 43 gene-by-sample entries in the recurrent-variant matrix, or 48.8%. *KRAS* G12D mutation contributes to each class, particularly to IPMN-PDAC. *GNAS* R844C mutations are also present in each class, predominantly in LG-IPMN samples. *KRAS* G12V and *GNAS* R844H are detected in all classes besides IPMN-PDAC samples, whereas *TP53* R273H appears in all except LG-IPMNs. All other mutations occur in two classes of lesions or fewer. *KRAS* Q61R and G12R appear in both LG- and HG-IPMN but not in PDAC samples. *KLF4* K409Q, *PIK3CA* R88Q, and *MST1* G673S, the only recurrent variants in their genes, follow the gene-level distributions shown in **Figure 2**. LG-IPMNs appear primarily dominated by *KRAS* and *GNAS* alterations, whereas HG-IPMNs and invasive lesions demonstrate broader variant diversity.

#### Variants restricted to individual classifications

Beyond the recurrent drivers, two variants confined to one or two classifications warrant technical caution. *PIK3CA* R88Q is absent from population reference databases and lies within the adaptor-binding domain, and Paniccia et al. likewise reported *PIK3CA* mutations in a minority of LG-IPMNs, though at VAFs low enough that they excluded such variants from their advanced-neoplasia analysis. R88Q was present here at 1.1% in both carrier samples, approximately eight supporting reads at a depth of 722, which is below the fraction at which a somatic call can be distinguished from formalin-induced deamination or sequencing noise. *MST1* G673S was observed in more than one sample, but *MST1* is not an established pancreatic driver gene. *MST1’s* locus carries several pseudogenes, *MST1P2*, *MST1P9*, and *MST1L*, whose near-identical sequence is a recognized source of read misalignment and false-positive variant calls in short-read data^36^.

#### Variant allele frequency distributions across diagnostic classifications

VAFs of *KRAS*, *GNAS*, and *TP53* mutations were compared across LG-IPMN, HG-IPMN, IPMN-PDAC, and nonIPMN-PDAC (**Figure 3C**). The distributions illustrate variability in VAFs both within and between diagnostic groups. These differences may reflect variation in tumor cellularity, clonal composition, and mutation abundance. Given the small number of observations in several groups, the VAF patterns were evaluated descriptively and should not be interpreted as evidence of statistically significant differences between classifications.

#### Pairwise mutation similarity across samples

Overlap across the cohort is sparse and shallow (**Figure 3D**). Of the 435 possible sample pairs, 104 (23.9%) shared at least one mutation identifier: 97 pairs shared a single variant, six shared two, and one pair of HG-IPMN samples shared three. Sharing did not concentrate within histopathological classes, and of the seven pairs sharing two or more variants, five were between samples of different classes, including a nonIPMN-PDAC sample that shared two variants with each of two HG-IPMN samples. At this depth of sharing the matrix is dominated by the recurrence of common hotspot variants across unrelated patients rather than by any class structure, which is consistent with the cosine similarity analysis reported below and limits what overlap between independent samples can establish about clonal relatedness (see Limitations).

### Mutational signature extraction and characterization

#### Characteristics of the extracted SBS96 signatures

Four mutational signatures, designated SBS96A to SBS96D, were extracted from the 31 SBS96 profiles by NMF (**Figure 4A**). SBS96A (34.3% of substitutions) combined C>T and T>C substitutions in nearly equal proportions (36.9% and 35.2%), and SBS96B (32.9%) was dominated by C>T substitutions with smaller contributions from every other substitution class. SBS96C (24.1%) was the most C>T-dominated of the four (68.4%), with its largest peaks at CpG contexts. In contrast, SBS96D (8.7%) was defined by two sharp peaks, C>A at TCT and C>T at TCG, which together accounted for 35.5% of the signature. These differences suggest that NMF captured variations in substitution patterns within the analyzed mutation profiles, although some extracted signatures may represent overlapping mutational processes.

**Figure 4.**
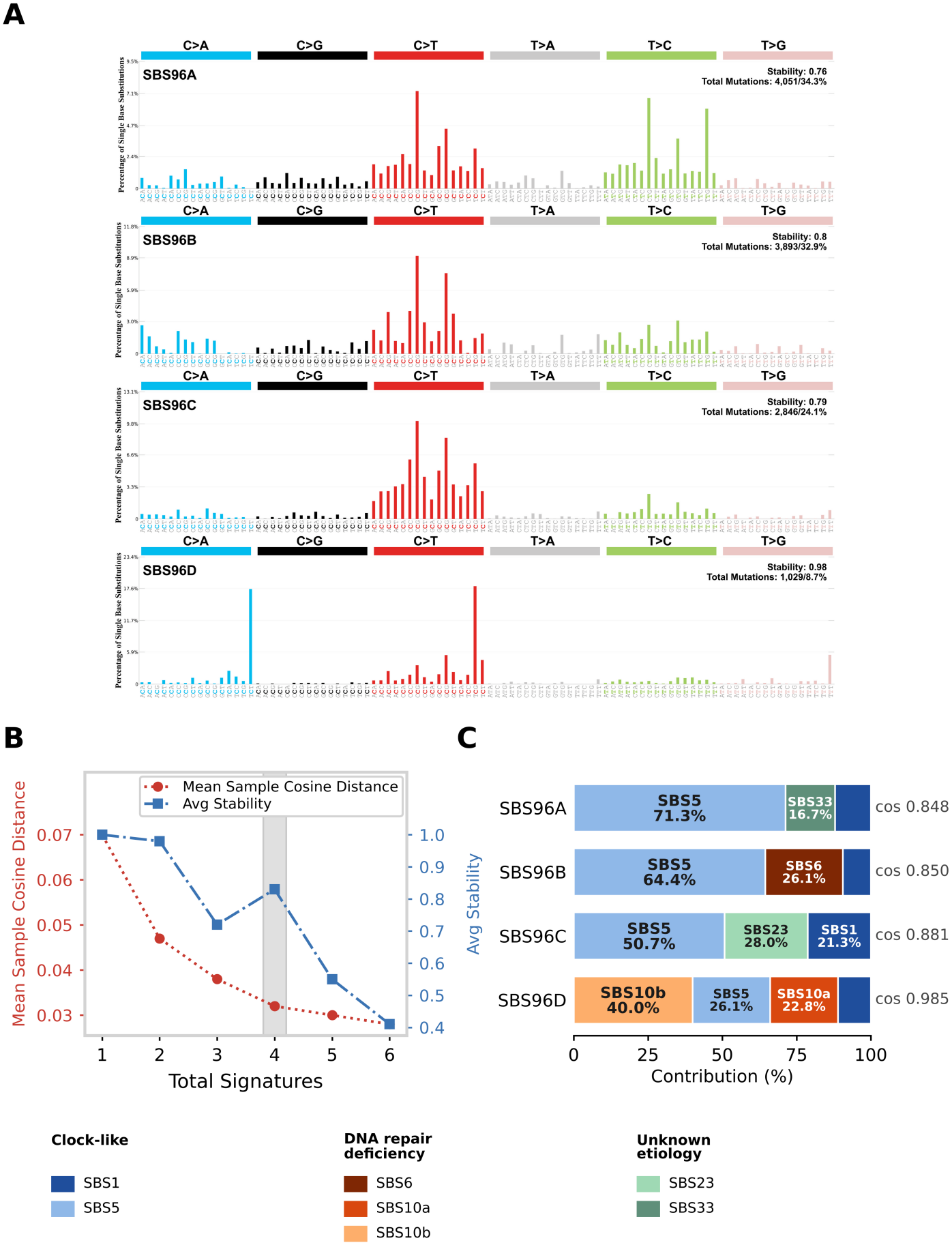
Mutational signature extraction. **(A**) De novo SBS96 signatures (SBS96A-D) extracted by NMF across the 96 trinucleotide contexts from germline-filtered variants with VAF ≥ 5%. (**B**) Selection of the number of signatures by mean sample cosine distance and average stability; four signatures, the solution suggested by SigProfilerExtractor, were selected. (**C**) Decomposition of the de novo signatures into COSMIC v3.5 reference signatures (% contribution) with the cosine similarity of each reconstruction; reference signatures are colored by proposed etiology.

#### Selection of the number of mutational signatures

To determine the appropriate number of signatures, we evaluated NMF performance using mean sample cosine distance and average signature stability across increasing numbers of extracted signatures (**Figure 4B**). Mean cosine distance measures reconstruction error, with lower values indicating better agreement between the original and reconstructed mutation profiles. Average stability assesses the reproducibility of signatures across repeated NMF runs, with higher values indicating greater consistency. Although the one-signature solution demonstrated the highest stability, it provided relatively poor reconstruction of the mutation profiles. Increasing the number of signatures improved reconstruction accuracy but reduced stability. Solutions with two and four signatures both met the stability criteria of SigProfilerExtractor (average stability 0.98 and 0.83; minimum stability 0.98 and 0.76), whereas the three-, five-, and six-signature solutions did not (minimum stability 0.59, −0.10, and −0.06, respectively). Four signatures, the solution suggested by SigProfilerExtractor, were therefore selected, as this solution kept every signature reproducible while further reducing reconstruction error (mean sample cosine distance 0.032 versus 0.047).

#### Comparison with COSMIC reference signatures

To investigate whether the extracted patterns resembled previously characterized mutational signatures, we compared them with the COSMIC reference database (**Figure 4C**). SBS96A, SBS96B, and SBS96C were each reconstructed mainly by SBS5 together with SBS1 and one further signature: SBS96A by SBS5 (71.26%), SBS33 (16.68%), and SBS1 (12.06%; cosine similarity 0.848), SBS96B by SBS5 (64.44%), SBS6 (26.08%), and SBS1 (9.48%; cosine similarity 0.850), and SBS96C by SBS5 (50.72%), SBS23 (28.02%), and SBS1 (21.26%; cosine similarity 0.881). SBS96D was reconstructed far more closely, by SBS10b (39.98%), SBS5 (26.08%), SBS10a (22.82%), and SBS1 (11.12%; cosine similarity 0.985), and its substitutions came almost entirely from a single IPMN-PDAC sample (see Discussion). These results indicate that the extracted profiles resemble combinations of previously described COSMIC signatures, although these mathematical similarities do not independently establish their biological origins. The filtered SBS matrices used for signature extraction carry a median of 302 substitutions per sample. Over a panel footprint of approximately 1.94 megabases this implies 156 substitutions per megabase, against a median panel TMB of 1.6 mutations per megabase, and the two measures are uncorrelated (Spearman rho = −0.09, p = 0.626). C>T substitutions account for 46.6% of the total, and 46.2% of those occur at CpG dinucleotides. The profiles remain similar to one another: median pairwise cosine similarity across the 31 samples is 0.905, similarity within a histopathological class is not detectably greater than between classes (mean cosine 0.8776 versus 0.8709; Mann-Whitney p = 0.808), and a single principal component accounts for 43.2% of the variance across all 31 profiles. Refitting the 31 SBS96 profiles against the exome-normalized COSMIC v3.6 catalogue gave largest mean exposures of SBS5 (0.194), SBS6 (0.114), SBS26 (0.083), SBS87 (0.080), and SBS33 (0.073). SBS87 is attributed to thiopurine exposure and has no expected basis in this cohort, and SBS6 and SBS26 arise from defective DNA mismatch repair, although only one sample in the cohort was microsatellite-unstable, a further indication that the input matrices carry non-somatic signal. Total substitution burden varied approximately 7-fold across the cohort (150 to 1,097 substitutions), was not correlated with the proportion of C>T substitutions occurring at CpG dinucleotides (r = −0.06), and showed no association with histopathological classification (Kruskal-Wallis p = 0.80).

### Gene-level mutation flags as additional clinical predictors

Adding binary mutation flags for *KRAS*, *GNAS*, *TP53*, and *RB1* to the clinical variables changed overall discrimination little (**Table 4**); the other eight genes in **Figure 2A** were each mutated in only two samples and were removed as too rare. With the nine Kyoto variables, the macro AUC moved from 0.663 to 0.668 (permutation p = 0.0198), and the model with gene flags scored higher in only 52% of seeds. With all 26 clinical covariates, the macro AUC rose from 0.614 to 0.653 and was higher with the flags in 94% of seeds, although the combined model did not reach significance by permutation (p = 0.0594). In both feature sets the gain was confined to LG-IPMN (Kyoto variables: 0.71 to 0.75; all covariates: 0.67 to 0.79) and IPMN-PDAC (0.68 to 0.75; 0.54 to 0.65), whereas HG-IPMN discrimination fell (0.50 to 0.46; 0.59 to 0.52), as did nonIPMN-PDAC discrimination with the Kyoto variables (0.76 to 0.71). The gene flags alone did not discriminate the four classes better than chance (macro AUC 0.544, p = 0.24); their highest single-class AUC, 0.67 for IPMN-PDAC, is consistent with the concentration of TP53 mutations in that group (5 of 7 samples). Gene-level flags therefore carry part of the clinically complementary information but do not reproduce the HG-IPMN discrimination obtained from the full mutational profile below.

### Mutation-only classification and clinical-genomic fusion

To predict tumor type from each patient’s own mutational profile rather than from the extracted de novo signatures, the ML models summarized each SBS96 profile as the six substitution classes and as exposures from the COSMIC v3.6 refit described above, together with gene-level mutation calls and panel metrics (Methods). These models used the unfiltered matrices, with a median of 65,311 substitutions per sample (approximately 33,665 per megabase, compared with a median panel TMB of 1.6), of which 83.1% were C>T substitutions. The filtered matrices used for signature extraction contained a median of 302. Mutational features classified the four histopathological groups only modestly above chance. Balanced accuracy was 0.387 ± 0.062 across 20 repetitions of stratified five-fold cross-validation, against a chance expectation of 0.250 and a stratified dummy baseline of 0.172, and a label permutation test of 100 shuffles on balanced accuracy returned p = 0.0594. Per-class one-versus-rest AUCs were 0.654 ± 0.092 for LG-IPMN, 0.811 ± 0.060 for HG-IPMN, 0.502 ± 0.095 for IPMN-PDAC, and 0.699 ± 0.090 for nonIPMN-PDAC, giving a macro mean of 0.667, and the corresponding permutation test on macro AUC returned p = 0.0198 (**Table 3**). Discrimination was therefore detectable by AUC but did not reach the conventional threshold for balanced accuracy. The four classes also differed considerably from one another, as HG-IPMN was identified consistently and with the narrowest spread of any class, while IPMN-PDAC was indistinguishable from chance. Based on out-of-fold probabilities averaged across the 20 repetitions, per-class recall was 0.73 for LG-IPMN and 0.86 for HG-IPMN but 0.14 for IPMN-PDAC and 0.33 for nonIPMN-PDAC (mean recall per repetition: 0.54, 0.59, 0.16, and 0.26; **Table 3**), and the errors were concentrated in the two carcinoma groups: six of the 13 carcinoma samples were assigned to one of the IPMN classes and a further four were exchanged between the two carcinoma groups, whereas only four of the 18 IPMN samples were misassigned and all four of those remained within the IPMN grades. The classifier therefore recovered the IPMN lesions, and to a lesser extent the grade distinction within them, but identified neither carcinoma group reliably and did not recover the distinction between IPMN-PDAC and nonIPMN-PDAC. At a cohort size of 31, the AUC for a given class moved by as much as 0.38 depending solely on how the cross-validation folds were partitioned (per-class ranges across the 20 repetitions were 0.44 to 0.81 for LG-IPMN, 0.68 to 0.94 for HG-IPMN, 0.34 to 0.72 for IPMN-PDAC, and 0.54 to 0.83 for nonIPMN-PDAC), such that an estimate based on five repetitions could differ from one based on 20 by more than the difference between competing model architectures. When the mutation model and the nine-variable Kyoto model were evaluated on the same 31 patients and folds (**Table 3**), the two arms were strongest in different classes: mutation-only discriminated HG-IPMN far better than clinical-only (AUC 0.81 versus 0.47), whereas clinical-only was stronger for IPMN-PDAC (0.72 versus 0.50). Equal-weight late fusion retained most of the mutation model’s HG-IPMN discrimination (0.80), raised IPMN-PDAC above mutation-only (0.64) though not to the clinical-only level, gave the highest AUCs of the three models for LG-IPMN (0.70) and nonIPMN-PDAC (0.73), and gave a macro AUC of 0.719 (permutation p = 0.0099), compared with 0.667 for mutation-only (p = 0.0198) and 0.646 for clinical-only (p = 0.0396). The clinical-only result here (0.646) differs from the nine-variable Kyoto result in **Table 2** (0.663) because it was evaluated on the 31 patients with SBS96 data using five-fold rather than four-fold cross-validation. This class-specific pattern suggests that clinical and genomic features can be complementary, but the fusion result should be described as exploratory, particularly given its dependence on variant filtering described below.

### Prediction of guideline features and ductal communication

When the target was changed from histopathological class to guideline-defined features, neither the clinical nor the mutational models predicted them reliably (**Table 5**). For the presence of at least one HRS (20 of 34 patients), the remaining clinical covariates gave an AUC of 0.510 (permutation p = 0.51); in the 31 patients with SBS96 data, the mutation-only model fell below chance (AUC 0.412) and fusion did not improve on the clinical model (0.481 versus 0.560; p = 0.51). For the presence of at least one WF (28 of 34 patients, leaving six without), the clinical model reached an AUC of 0.638 (p = 0.35) in all patients and 0.670 in the 31-patient subset, the mutation-only model again fell below chance (0.370), and fusion lowered the AUC to 0.557 (p = 0.34). Ductal communication (main duct in 13 of 34 patients) was the only target for which the mutation model approached the clinical model (0.566 versus 0.585) and fusion gave the highest AUC (0.610), but this did not reach significance (p = 0.18), and the clinical-only model in all 34 patients reached 0.593 (p = 0.27). At this sample size, AUCs below 0.50 indicate the absence of a usable signal rather than a reversed association.

### Effect of variant filtering on mutation-based classification

Removal of germline-annotated variants and low-allele-frequency calls reduced the median number of substitutions per sample from 65,311 to 25,356 at a VAF threshold of 0.5% and to 302 at a threshold of 5%, and mutation-based classification declined at each threshold (**Table 6**). The mutation-only macro AUC decreased from 0.667 to 0.608 and 0.424, and balanced accuracy from 0.387 to 0.331 and 0.205. At 0.5%, balanced accuracy remained significant by permutation (p = 0.0198) but macro AUC did not (p = 0.0594), and at 5% neither was significant (p = 0.4653 and 0.8515) and all per-class AUCs were below 0.5. The largest decrease was for HG-IPMN, from 0.81 in the unfiltered data to 0.67 and 0.37. The fusion macro AUC decreased from 0.719 to 0.663 and 0.559, remaining slightly above the clinical-only model (0.646) at 0.5% but fell below it at 5%, where adding the mutation arm reduced balanced accuracy from 0.404 to 0.303. For HRS and WF, fusion did not meaningfully improve on the clinical model at any threshold (fusion AUC 0.478 to 0.576, compared with 0.560 and 0.670 for clinical-only; all p ≥ 0.30), the only gain being a small one for HRS at 0.5% (0.576 versus 0.560). For ductal communication, the mutation-only AUC was lowest at 0.5% (0.538) and highest at 5% (0.649), and fusion also reached its highest AUC at 5% (0.666, p = 0.089, compared with 0.610 and p = 0.18 in the unfiltered data), although none of these results was significant.

## DISCUSSION

### Clinical-first interpretation

In this work, we evaluated 34 IPMN and PDAC clinical and mutational profiles as an addition to existing clinical assessment rather than as a replacement for it. The reduced Kyoto-variable analysis and broader clinical models showed limited discrimination between certain categories, particularly HG-IPMN. With 34 patients, the additional covariates appear to contribute more noise than signal, and the guideline variables capture most of the clinical discrimination available; the nine Kyoto variables were therefore used as the clinical arm of the fusion analysis. Mutation-only classification identified HG-IPMN far more consistently than the clinical model, and fusion retained most of that advantage while recovering part of the clinical model’s discrimination of IPMN-PDAC. The observed benefits were class-specific rather than uniform and also depended on the input data, as both the mutation-based signal and the gain from fusion decreased when germline variants and low-allele-frequency calls were removed and were no longer present at a 5% threshold. Simple gene-level mutation status did not substitute for this complementarity. Adding flags for the recurrently mutated genes to either clinical feature set improved LG-IPMN and IPMN-PDAC discrimination but lowered HG-IPMN discrimination, the class in which the full mutation model performed best, and the flags alone did not discriminate the groups above chance. With only four genes common enough to retain, and *KRAS* mutated in most samples of every group, binary flags carry little information beyond what the clinical variables already encode. The HG-IPMN signal of the mutation model therefore appears to come from features other than the presence or absence of driver mutations, although, as discussed below, those features are themselves affected by the quality of the substitution matrices. With respect to the molecular aims set out in the Introduction, (i) the classification dendrogram placed HG-IPMN between LG-IPMN and the two carcinoma groups, although this ordering would reverse with a single change in sample assignment (**Figure 3A**); (ii) mutational features did not distinguish IPMN-PDAC from nonIPMN-PDAC, the two carcinoma groups being exchanged for one another more often than either was identified correctly; and (iii) IPMN and nonIPMN-PDAC samples did share recurrent hotspot variants, including *KRAS* G12D and, in two nonIPMN-PDAC samples, *GNAS*, but sharing at this depth reflects recurrent drivers rather than clonal relatedness (**Figure 3D**).

The secondary analyses point in the same direction, since HRS and WF are defined by imaging and laboratory findings and, once those findings were removed, the remaining clinical covariates predicted them weakly or not at all and the mutational features added nothing, which is expected if these guideline features reflect lesion morphology rather than the somatic alterations or substitution patterns measured here. WF prediction was further limited by class imbalance, with only six patients without a WF. Ductal communication was the one target for which fusion gave a small, non-significant gain; given the higher malignant potential of main-duct lesions, this would be worth testing in a larger cohort.

### Germline, somatic, and low-frequency variants in classification

The unfiltered matrices include somatic mutations, germline variants, and low-allele-frequency calls, and the decrease in performance with filtering indicates that much of the mutation-based signal came from the variants that were removed. Because inherited genetic background, including susceptibility variants in genes such as *BRCA1* and *BRCA2*, and somatic mutations both influence tumor biology, it is reasonable for a predictive model to use both. Improved prediction does not, however, mean that the model has captured tumor biology. In FFPE tissue, low-allele-frequency calls include formalin-induced deamination and sequencing artifacts, and germline variation may differ between patients for reasons unrelated to lesion grade, so in a cohort of 31 patients the contributions of germline variation, somatic mutation, and technical artifact to the unfiltered signal cannot be separated. The comparison across filtering levels nonetheless shows which information can be reliably obtained from targeted panel data. In a larger cohort, providing the model with allele frequency and germline or somatic status as features, rather than filtering variants by threshold, would allow these contributions to be distinguished.

### Gene-level alterations across IPMN grades and PDAC

Compared with published progression models, the distribution of recurrent drivers across the four classifications is more consistent with a branching than a strictly stepwise model. *KRAS* alteration is present across all four classifications and is the most plausible initiating event. *GNAS* is concentrated within the IPMN classifications rather than shared equally with the invasive subtypes. *TP53* is concentrated in the invasive classifications, consistent with a late gatekeeper function at the variant level. *KLF4*, by contrast, was confined to HG-IPMN in this cohort, which runs counter to the published literature, as discussed below. These findings can be positioned against the progression models proposed for IPMN-PDAC. Omori et al. classified IPMN-related PDAC into sequential, branch-off, and de novo subtypes according to which driver mutations a PDAC shares with its concurrent IPMN, and their branch-off subtype is defined by PDAC and IPMNs carrying identical *KRAS* but divergent *GNAS* mutations. Shared *KRAS* therefore does not by itself distinguish sequential progression from divergent evolution, and the recurrence of *KRAS* G12D across all four classifications here reflects the status of *KRAS* as the earliest and most widely shared driver rather than clonal relatedness between the lesions sampled.

#### KRAS

The distribution of *KRAS* alterations closely parallels the *KRAS* variant categories reported by Omori et al., who tracked G12V, G12D, G12R, and Q61H/R across invasive carcinomas, IPMNs, and microscopic neoplastic lesions. Omori et al. reported *KRAS* mutations in 95.2% of concomitant PDAC and 97.4% of coexisting IPMNs, and observed that identical *KRAS* mutations between a PDAC and its coexisting IPMN were associated with a significantly shorter distance between the two lesions, interpreting shared *KRAS* variants as evidence of clonal relatedness. They concluded that *KRAS* alteration represents the earliest event in IPMN-related tumorigenesis, having detected it in more than 90% of the microscopic neoplastic lesions they examined regardless of progression subtype.

#### GNAS

*GNAS* status offers the most informative comparison with the published progression models. Omori et al. found *GNAS* mutations in 67% of sequential-subtype PDAC but in 0% of both branch-off and de novo PDAC (p = 0.0000508), while the coexisting IPMNs of all three subtypes carried *GNAS* at comparable frequency (67%, 55%, and 80% respectively, p = 0.527), establishing *GNAS* status within the invasive compartment rather than within the precursor as the feature distinguishing true sequential progression from divergent or independent origin. Paniccia et al. reached a compatible conclusion from cyst fluid, reporting that *GNAS* and *BRAF* alterations were 100% specific for IPMNs and that *MAPK*/*GNAS* mutations identified a mucinous cyst with 90% sensitivity and 100% specificity, figures derived from the 251 patients with surgical pathology within a prospective series of 1,933 tested specimens. While the concentration of *GNAS* alterations within the IPMN classifications is consistent with both studies, the presence of *GNAS* within two samples classified as nonIPMN-PDAC is not, since neither study observed *GNAS* in PDAC arising independently of an IPMN. Rather than contradicting those findings, this discrepancy may indicate an unrecognized IPMN component within those two lesions, a difference in how concomitant and nonIPMN-PDAC are distinguished histologically, or the retention of a germline or technical variant at the *GNAS* locus, and resolving which of these applies would require review of the original pathology alongside germline-filtered variant calls.

#### Tumor suppressors: TP53 and CDKN2A

The tumor suppressor findings align more straightforwardly with the published models, as Paniccia et al. reported alterations in *TP53*, *SMAD4*, or the *mTOR* genes in 86% of IPMNs with advanced neoplasia compared with only 6% of IPMNs with low-grade dysplasia, and identified *CDKN2A* alterations exclusively within IPMNs carrying advanced neoplasia. Omori et al. similarly observed *TP53* abnormality in 80% of de novo and 64% of branch-off PDAC compared with 33% of sequential PDAC, a gradient that did not reach significance (p = 0.0893), describing *TP53* as a key gatekeeper during the progression of IPMN to invasive carcinoma, with deleterious *TP53* mutations present in 42.4% of all IPMN-related PDAC. Our distribution of *TP53* alterations is consistent with the threshold behavior both studies describe, in which tumor suppressor loss accumulates at the transition to high-grade dysplasia and invasion rather than accompanying the initiating driver mutations, although in this cohort the enrichment of *TP53* in IPMN-PDAC did not survive correction for multiple testing (q = 0.67).

#### KLF4: a discrepancy with the published literature

Beyond Omori et al.^21^ and Paniccia et al.^22^, the *KLF4* finding requires direct comparison with the published description of *KLF4* mutation in IPMN, and that comparison does not support reading the present *KLF4* finding as a marker of high-grade disease. Fujikura et al.^37^ performed multi-region whole-exome sequencing of 76 regions from 17 IPMNs containing both low-grade and high-grade dysplasia and identified *KLF4* as a driver of IPMN tumorigenesis, with hotspot mutations at one of two codons, K409 and S411, in 53% (9 of 17) of the IPMNs examined. Four substitutions were observed at these hotspots, K409Q, K409E, S411Y, and S411F. Critically, the prevalence of *KLF4* mutation differed significantly between grades in the direction opposite to the pattern observed here: 40% of low-grade components carried a *KLF4* mutation compared with 15% of high-grade components (p = 0.049), the hotspot mutations were confined to the low-grade component in 6 of the 9 mutant cases and shared between low-grade and high-grade components in the remaining 3, and no *KLF4* mutation was limited to a high-grade component in any case. The same enrichment was reproduced in an independent cohort of 63 IPMN cyst fluid samples, and under the earlier three-tiered grading scheme prevalence fell monotonically from 50% in low-grade to 39% in intermediate-grade and 15% in high-grade dysplasia (p = 0.023). Fujikura et al. accordingly describe *KLF4* as unique among pancreatic driver genes in being enriched in LG-IPMN, and propose that *KLF4* mutations are selected early in pancreatic tumorigenesis and then selected against as lesions progress. The restriction of *KLF4* K409Q to HG-IPMN samples in the present cohort therefore contradicts rather than replicates that observation, and should be reported as a discrepancy.

Three explanations are worth separating before the finding is interpreted. First, the present cohort contains 7 HG-IPMN and 12 LG-IPMN samples, and a single-sample difference can reverse an apparent restriction at that size, and the exact test reported in the Results (2 of 7 HG-IPMN versus 0 of 27 other samples, p = 0.037, q = 0.90) does not support a claim of exclusivity. Second, the present samples are single regions per lesion whereas Fujikura et al. sampled multiple regions per IPMN and observed *KLF4* mutations that were regionally confined, so a low-grade region carrying *KLF4* can be missed by single-region sampling. Third, the panel used here targets a different set of positions than whole-exome sequencing. Separately, *KLF4* protein expression has since been reported as dysregulated in IPMN by Zuo et al.^38^, which concerns expression rather than mutation, indicating that *KLF4* dysregulation in IPMN has independent support at the protein level.

### Mutational signatures

Signature analysis was limited to germline-filtered variants with a VAF of at least 5% because the unfiltered matrices are not suitable for this purpose. As reported in the Results, the unfiltered matrices contain roughly four orders of magnitude more substitutions per megabase than the panel’s TMB and are dominated by C>T substitutions, consistent with unfiltered germline variation and with cytosine deamination from formalin fixation. After removal of germline variants the pronounced excess of C>T substitutions was substantially reduced, although C>T substitutions remained dominant. The filtered matrices still contained roughly two orders of magnitude more substitutions per megabase than the panel’s TMB, the two measures are not correlated, the profiles remain similar across samples and classes, and 93% of the retained substitutions had no somatic classification from the panel pipeline, which suggests off-target or other unclassified calls rather than somatic tumor mutations. The decompositions therefore mostly describe the matrices as generated rather than mutational processes within the lesions, with the exception of SBS96D discussed below. SBS96A, SBS96B, and SBS96C were each attributed mainly to SBS5 (71.26%, 64.44%, and 50.72%), with smaller SBS1 contributions (12.06%, 9.48%, and 21.26%). SBS1 arises from spontaneous deamination of 5-methylcytosine at CpG dinucleotides and accumulates with cell division, producing clock-like behavior; SBS5 is similarly clock-like but comparatively featureless across trinucleotide contexts and, although present in nearly every cancer type, has an etiology that remains undetermined. Their combined dominance suggests that these three signatures partly reflect endogenous, age-associated mutagenesis common to the cohort, although a featureless profile such as SBS5 can also absorb diffuse substitution patterns of non-somatic origin. The reconstructions were also inexact (cosine similarity 0.848 to 0.881, with L1 errors of 47.0% to 65.0%), so these attributions are better described as similarities in pattern than as reconstructions. The remaining component differed between signatures, with SBS96A carrying SBS33 (16.68%) and SBS96C carrying SBS23 (28.02%), both of unknown etiology, whereas SBS96B carried SBS6 (26.08%), which arises from defective DNA mismatch repair. Mismatch repair deficiency produces microsatellite-unstable, heavily mutated tumors, whereas only one sample in this cohort was microsatellite-unstable and it contributed a small fraction of SBS96B, so the SBS6 assignment is more plausibly a fitting artifact than evidence of mismatch repair deficiency across the cohort. SBS96D differed from the other three signatures in that it was the most reproducible (stability 0.98) and the only one closely matched by reference signatures (cosine similarity 0.985). It was attributed mainly to SBS10b (39.98%) and SBS10a (22.82%), the two signatures that arise from mutations in the exonuclease proofreading domain of DNA polymerase epsilon (POLE), and its two dominant peaks, C>A at TCT and C>T at TCG, are the defining substitutions of POLE proofreading deficiency. Almost all of its substitutions (86%) were assigned to a single IPMN-PDAC sample, the sample with by far the highest panel TMB in the cohort (274.7 mutations per megabase), whose panel calls include the POLE exonuclease-domain hotspot mutation P286R at a VAF of 25.4%, and all substitutions in that sample were assigned to SBS96D. SBS96D therefore reflects a genuine somatic mutational process, POLE proofreading deficiency, in one hypermutated tumor rather than a process shared across the cohort.

The C>A component of SBS96D is also confined to a single TCT context rather than spread across contexts, as would be expected of C>A substitutions arising from oxidative damage to guanine during specimen handling and storage^39^, which makes an oxidative-damage artifact an unlikely source of this component. *POLE* P286R is a recurrent hotspot in the exonuclease domain that has been described mainly in colorectal and endometrial carcinoma, where loss of proofreading activity results in an ultramutated phenotype^40,41^, and *POLE* mutations have been associated with improved outcomes after immune checkpoint inhibitor therapy across several cancer types^42^. The frequency of POLE proofreading mutations in IPMN-derived PDAC has not, to our knowledge, been reported, and since the mutation was found in a single tumor here, its incidence should be examined in a larger series of IPMN-derived carcinomas. Apart from the SBS1 and SBS5 components of SBS96A, SBS96B, and SBS96C and the POLE signatures of SBS96D, the comparison to the COSMIC database did not produce credible matches to the canonical signatures that might be anticipated in pancreatic neoplasia, such as APOBEC, DNA repair deficiency, or oxidative damage signatures; the mismatch repair deficiency signature matched in SBS96B (SBS6) is implausible across this cohort, as discussed above. Rather than indicating the absence of these processes, this discrepancy may reflect the limited size of the cohort, the restricted genomic outline of our targeted panel relative to the whole-exome and whole-genome data from which the COSMIC signatures were derived, or the presence of technical artifact within the input matrices, each of which would reduce the measured similarity between extracted and reference signatures. Accordingly, NMF was used as an exploratory approach to characterize substitution patterns within the available data, rather than to establish novel mutational signatures or identify distinct underlying mutational processes.

### Limitations

The present cohort comprises independent samples rather than the paired IPMN and PDAC lesions microdissected from the same pancreas that underpin the Omori analysis. Variant sharing observed here therefore reflects the recurrence of common hotspot variants across patients rather than clonal relatedness within a patient, and comparisons with the sequential model should be framed as concordance rather than as independent confirmation of clonal origin. A direct test would require paired lesions, in which the number of variants shared between IPMN-PDAC and its coexisting IPMN could be compared with the number shared between nonIPMN-PDAC and coexisting IPMN.

Two further limitations bear directly on the ML result. The first concerns the input, since, as discussed above, the mutation-based signal depends on germline variants and low-confidence calls in the unfiltered matrices and therefore cannot be attributed to somatic tumor biology, and the filtered matrices still contain many more substitutions than the panel’s somatic calls, most of which have no somatic classification.

The second is the size of the cohort, as 31 samples distributed across four classes leave as few as six in the smallest group. The small cohort limits the precision of performance estimates and results in substantial variability across cross-validation partitions. The borderline classification result for the unfiltered data (permutation p = 0.0198 for macro AUC but 0.0594 for balanced accuracy) should therefore be read as weak evidence at this sample size and with these inputs, neither as a demonstrated signal nor as evidence that mutational profile is uninformative about histopathological category.

## CONCLUSIONS

In this small, retrospective tissue cohort, clinical covariates and mutation features derived from all called variants provided partly complementary information for distinguishing IPMN grades and PDAC subtypes, and the mutation-only model performed best for HG-IPMN. This signal and the gain from clinical-genomic fusion decreased as germline variants and low-allele-frequency calls were removed and were no longer present at a 5% threshold, so they cannot yet be considered somatic markers of grade, and the clinical guideline variables remain the more reliable basis for classification. Signature analysis of the filtered variants identified a POLE proofreading-deficiency signature in the one hypermutated, POLE-mutant tumor, showing that strong tumor-specific mutational processes can be detected in these data. These and all other observations rest on a limited number of samples, with as few as six in the smallest group, and would be strengthened by the addition of new samples, ideally with paired lesions and panel-restricted variant calls, and by external validation.

## DATA AVAILABILITY

The access to repository containing the analysis codes will be available upon reasonable request to the authors.

## USE OF GENERATIVE AI TOOLS

The authors used Claude Opus 5.5 to help write analysis scripts and polish the manuscript text. All computational results, scientific interpretations, and conclusions were independently verified by the authors.

## ACKNOWLEDGMENTS

The research in this publication was supported in part by the National Institutes of Health/National Cancer Institute (R37-CA229810 awarded to J.B.P. and D.K.J.), the Tissue Core, Molecular Genomics Core, Collaborative Data Services Core, and the Biostatistics and Bioinformatics Shared Resource at the H. Lee Moffitt Cancer Center and Research Institute, an NCI-Designated Comprehensive Cancer Center (P30-CA076292).

